# Hepatitis A in Transition in Jordan: Emerging Direct and Indirect Impact of Childhood Vaccination Amid Declining Natural Exposure

**DOI:** 10.64898/2026.12.24.26370515

**Authors:** Issa Abu-Dayyeh, Layan Sukik, Ahmad Al-Tibi, Mohammad Ghunaim, Thaer Hasan, Hiam Chemaitelly, Amid Abdelnour, Laith J. Abu-Raddad

## Abstract

**Background:** Childhood hepatitis A virus (HAV) vaccination was introduced in Jordan on July 1, 2020. This study investigated HAV epidemiology and vaccination-associated effects.

**Research design and methods:** Biolab Diagnostic Laboratories records (February 2010–May 2026) were retrospectively analyzed to assess total anti-HAV seroprevalence and IgM seropositivity by age, birth cohort, calendar period, and vaccination eligibility. Analyses used modified Poisson regression and exploratory birth-date cutoff analyses.

**Results:** Among 10,871 individuals, total anti-HAV seroprevalence was 55.3% (95% CI: 53.8–56.7%; n=4,409) and IgM seropositivity 13.0% (95% CI: 12.3–13.7%; n=9,090). Seroprevalence was approximately 90% among those born before 1970 versus 41.0% among those born in 1990– 1999, and lowest (40.4%) at ages 20–29 years. IgM seropositivity approached 40% among children/adolescents versus 7%–9% among young adults. Vaccine-eligible children had higher seroprevalence (84.6% versus 60.9%) and lower IgM seropositivity (3.9% versus 39.8%) than non-eligible children/adolescents, with findings consistent across birth-date cutoff analyses. Following vaccine introduction, multivariable-adjusted IgM seropositivity was 57% lower in 2022–May 2026 than in the initial study period (95% CI: 45%–66% lower).

**Conclusions:** Serology showed markedly reduced infection among vaccine-eligible children and suggested herd protection beyond them. Declining natural exposure across generations leaves younger adults increasingly susceptible.

## Introduction

Hepatitis A virus (HAV) is a major cause of acute viral hepatitis worldwide, with an estimated 159 million infections and 39,000 associated deaths globally in 2019 [1–3]. Transmitted primarily through the fecal-oral route, HAV infection is closely associated with socioeconomic conditions, sanitation, and access to safe drinking water [2,4]. In highly endemic settings, most infections occur asymptomatically during early childhood, resulting in widespread naturally acquired immunity by adulthood [3,5,6]. However, improvements in living conditions and sanitation have reduced childhood transmission in many countries, driving a transition toward intermediate or low endemicity [5–8]. Consequently, increasing proportions of adolescents and adults remain susceptible to infection, potentially increasing the burden of clinically apparent disease and the risk of outbreaks despite declining transmission [5–8].

HAV vaccination is an effective preventive intervention, with World Health Organization (WHO) recommendations guided by local epidemiology and cost-effectiveness [2,9]. WHO classifies HAV endemicity based on age-specific anti-HAV immunoglobulin G (IgG) seroprevalence as high (≥90% by age 10 years), intermediate (≥50% by age 15 years but <90% by age 10 years), low (≥50% by age 30 years but <50% by age 15 years), or very low (<50% by age 30 years) [2]. Routine childhood vaccination is recommended in settings transitioning from high to intermediate endemicity, where declining childhood exposure increases susceptibility at older ages and vaccination is cost-effective [2,9]. Conversely, routine large-scale vaccination is generally not recommended in highly endemic settings, where most infections occur asymptomatically during early childhood [2,9]. In such settings, reductions in transmission without sufficiently high vaccination coverage could shift infections toward adolescence and adulthood, when clinically apparent disease is more common, potentially increasing the overall disease burden [2,9]. In low- and very-low-endemicity settings, targeted vaccination of populations at increased risk should be considered [2,9].

The Middle East and North Africa (MENA) region has experienced heterogeneous epidemiological transitions, with declining childhood exposure and increasing susceptibility at older ages in several countries, while high endemicity persists in others [10–14]. Routine childhood HAV vaccination has been introduced in several countries, including Bahrain, Oman, Qatar, Saudi Arabia, and Tunisia [10].

Jordan appears to have undergone a transition in HAV epidemiology over recent decades [15–19]. An early serosurvey conducted in the 1980s documented nearly universal HAV exposure by early childhood [15], while subsequent laboratory-based surveillance indicated a decline in reported HAV occurrence during the 1990s and early 2000s [16]. A community-based serosurvey conducted in 2008 found that seroprevalence was 44% among children aged 5–9 years and 78% among adolescents aged 15–19 years, suggesting a transition toward intermediate endemicity [17]. A subsequent hospital-based study conducted in 2020–2021 also reported relatively low seroprevalence among children and young adults [18]. Although these studies differed in sampling and methodology, their findings are consistent with a substantial decline in childhood HAV exposure and a shift toward infection acquisition at older ages [15–18].

In response to this epidemiological transition, a dynamic transmission modeling study projected that routine childhood HAV vaccination in Jordan could substantially reduce HAV-related morbidity and be cost-effective [20,21]. Subsequently, on July 1, 2020, Jordan introduced HAV vaccination into its national childhood immunization program, with two doses scheduled at 12 and 18 months of age [22]. More recent studies have examined public knowledge and attitudes toward HAV vaccination and characterized the clinical manifestations of hospitalized HAV cases [23,24].

Despite this accumulating evidence, important gaps remain in understanding the evolution of HAV epidemiology in Jordan, particularly whether the introduction of routine childhood vaccination has produced an emerging signature in serological patterns against the background of longer-term changes in natural HAV exposure. This study aimed to address these gaps by characterizing HAV serological patterns and trends over approximately 16 years, spanning periods before and after the introduction of routine childhood vaccination. Specifically, the study examined total anti-HAV seroprevalence and anti-HAV immunoglobulin M (IgM) seropositivity across age groups, calendar periods, and birth cohorts to investigate the longer-term epidemiological transition potentially associated with improvements in sanitation and hygiene, identify emerging serological patterns suggestive of vaccination impact, and assess demographic and healthcare-related factors associated with these outcomes.

## Methods

### Study population and data sources

This retrospective laboratory-based study analyzed HAV testing records from Biolab Diagnostic Laboratories (Biolab) in Jordan between February 2, 2010, the date of the first available HAV test, and May 31, 2026, the end of the study period. Established in 2001, Biolab is a private, accredited diagnostic laboratory network that has expanded over time and currently operates 28 branches across major urban centers in Jordan, as described in our previous work [25]. The network provides diagnostic services to a diverse population, including individuals presenting directly for testing and those referred by physicians, healthcare facilities, and other diagnostic laboratories, as detailed in our previous studies using Biolab data [26–29].

The study database included all total anti-HAV and anti-HAV IgM testing records captured by Biolab’s electronic Laboratory Information Management System (LIMS), implemented in 2010. Extracted data included demographic characteristics (sex, date of birth, and insurance status), encounter type (outpatient/walk-in, physician referral, or laboratory referral), testing location (Biolab branch), test date, test type, laboratory test results, and assay kit identifiers.

Each individual was assigned a unique registration number at their first encounter with Biolab, under which all subsequent tests and encounters were recorded, enabling longitudinal linkage of testing records [26,27]. Data quality was supported by standardized registration procedures and an automated alert system that flags potential duplicate registrations based on identifying information, such as name and phone number, including instances in which different registration numbers may have been assigned to the same individual [26,27]. Before analysis, personal identifiers were removed and registration numbers were replaced with unique de-identified research identifiers, preserving the ability to link repeated tests from the same individual.

### Study design

A retrospective cross-sectional study was conducted to estimate total anti-HAV seroprevalence and anti-HAV IgM seropositivity and examine factors associated with each outcome. Total anti-HAV seroprevalence was defined as the proportion of individuals with a reactive total anti-HAV test among those tested for this marker, while anti-HAV IgM seropositivity was defined as the corresponding proportion with a reactive anti-HAV IgM test among those tested for IgM. As anti-HAV IgM is generally indicative of current or recent infection, IgM seropositivity was interpreted as an indirect indicator of recent HAV infection activity rather than a direct measure of population incidence [30,31].

Individuals were eligible for inclusion if they had undergone at least one total anti-HAV or anti-HAV IgM test during the study period, with no additional exclusion criteria. To preserve the individual-level cross-sectional design and avoid overrepresentation of individuals tested repeatedly, only one test per individual was randomly selected for each serological marker within the analytical period under consideration. For analyses covering the full study period, selection was performed from all available tests for each individual and marker. For analyses of successive 3-year periods, selection was performed separately within each period, allowing individuals tested across multiple periods to contribute one observation to each respective period. No missing or equivocal HAV test results were identified, and data on all covariates were complete.

Both outcomes were examined by 10-year age group, sex, testing location, calendar year, insurance status, and encounter type. Testing location was defined by the governorate of the Biolab branch where testing was recorded, rather than necessarily the individual’s governorate of residence, and categorized as Amman, Irbid, Zarqa, or other governorates (Aqaba, Balqa, Jerash, Karak, Ma’an, Madaba, and Tafilah). Age, calendar year, and other encounter-related characteristics were determined from the selected test record. Insurance status was classified as insured or uninsured, and encounter type as outpatient/walk-in, physician referral, or laboratory referral. Serological patterns were further examined by 10-year birth cohort and across successive 3-year calendar periods, with the final period truncated at May 31, 2026.

To explore serological patterns in relation to the introduction of routine childhood HAV vaccination on July 1, 2020 [22], individuals were classified into four groups according to age and vaccination eligibility: vaccine-eligible children, non-vaccine-eligible children/adolescents, young adults, and older adults. Vaccine-eligible children were defined as those born on or after July 1, 2019, who were aged ≥1 year at testing. Non-vaccine-eligible children/adolescents included individuals aged <20 years who did not meet these criteria, including infants aged <1 year. Young adults were defined as individuals aged 20–39 years and older adults as those aged ≥40 years. Vaccination eligibility was based on birth date and age at testing rather than confirmed vaccine receipt, as individual vaccination histories were unavailable.

To contextualize our findings and compare them with national surveillance patterns, data on notified HAV cases from 2008 to 2025 were obtained from the Jordan Ministry of Health [32]. These data cover the public and private sectors, university hospitals, and the royal medical services.

### Laboratory methods

Total anti-HAV antibodies were measured using the Elecsys Anti-HAV [33] and Elecsys Anti-HAV II [34] assays, while anti-HAV IgM antibodies were measured using the Elecsys Anti-HAV IgM assay [35] (Roche Diagnostics GmbH, Mannheim, Germany). All assays were performed at Biolab Diagnostic Laboratories using electrochemiluminescence immunoassay technology on cobas immunoassay systems, following the manufacturer’s instructions [33–35].

The Elecsys Anti-HAV assay was used during 2013–2022 and in 2024, while Elecsys Anti-HAV II was used during 2010–2012 and 2021–2026. The alternating and overlapping use of the two assays reflected reagent availability through routine laboratory procurement rather than any deliberate clinical or methodological change. Elecsys Anti-HAV IgM was used throughout the study period (2010–2026).

Total anti-HAV results were reported in international units per liter (IU/L) for Elecsys Anti-HAV and as a cutoff index (COI) for Elecsys Anti-HAV II, whereas anti-HAV IgM results were reported as COIs [33–35]. Results were classified as reactive or non-reactive according to the manufacturer’s criteria, with reactivity thresholds of ≥20 IU/L for Elecsys Anti-HAV, COI ≤1.0 for Elecsys Anti-HAV II, and COI ≥1.0 for Elecsys Anti-HAV IgM [33–35]. Total anti-HAV reactivity indicated the presence of HAV-specific antibodies, reflecting previous infection, vaccination, or current infection, without distinguishing among these states [33,34,36,37]. Anti-HAV IgM reactivity indicated the presence of HAV-specific IgM antibodies, generally consistent with current or recent infection [35].

Manufacturer-reported performance evaluations demonstrated high diagnostic accuracy across the three assays. Elecsys Anti-HAV had a reported clinical sensitivity of 100% and clinical specificity of 98.9% [33]. Elecsys Anti-HAV II demonstrated 100% relative sensitivity in evaluated samples from vaccinated individuals and patients with acute or resolved HAV infection, and 99.7% relative specificity among samples submitted for routine anti-HAV testing [34]. Elecsys Anti-HAV IgM demonstrated 100% relative sensitivity in samples from clinically characterized patients with acute HAV infection and 100% relative specificity in the evaluated comparison populations [35]. These estimates reflect performance under the manufacturers’ evaluation conditions and do not exclude occasional false-positive or false-negative results in clinical practice.

### Statistical analysis

Study population characteristics were summarized using counts and proportions for categorical variables and medians and interquartile ranges (IQRs) for continuous variables. Total anti-HAV seroprevalence and anti-HAV IgM seropositivity were estimated as proportions, with corresponding 95% confidence intervals (CIs) calculated using the Wilson score method, which provides improved coverage compared with the conventional normal approximation, particularly for small samples and proportions approaching 0 or 1 [38]. Pearson’s chi-square tests were used to assess differences in seroprevalence and seropositivity across population characteristics. Individuals tested for both serological markers contributed to both marker-specific analyses.

Factors associated with total anti-HAV seroprevalence and anti-HAV IgM seropositivity were examined separately using univariable and multivariable modified Poisson regression with robust sandwich standard errors [39,40]. Regression coefficients were exponentiated to estimate unadjusted prevalence ratios (PRs) and adjusted prevalence ratios (APRs), with corresponding 95% CIs.

For each outcome, two multivariable models were fitted, both adjusting for age group, sex, testing location, insurance status, encounter type, and calendar year of testing. The models differed in their specification of calendar year to assess temporal patterns. Model 1 included calendar year as a categorical variable, grouped into four periods (2010–2013, 2014–2017, 2018–2021, and 2022–May 2026), with 2010–2013 serving as the reference period. These periods were selected to ensure sufficient sample sizes for reliable estimation while capturing broad changes in HAV epidemiology over time. Model 2 included calendar year as a continuous variable to assess the overall temporal trend, with the APR representing the multiplicative change in seroprevalence or seropositivity associated with each additional calendar year.

To explore serological patterns potentially associated with the introduction of routine childhood HAV vaccination, an exploratory analysis was conducted, conceptually informed by the regression discontinuity framework, which examines changes in outcomes around predefined intervention-eligibility thresholds [41]. July 1, 2019, was used as the birth-date cutoff for vaccination eligibility, corresponding to children reaching 12 months of age on or after the introduction of routine vaccination on July 1, 2020 [22]. Total anti-HAV seroprevalence and anti-HAV IgM seropositivity were examined across cumulative birth-date intervals extending from one to five years before and after the cutoff. These overlapping intervals were used to characterize differences in serological patterns across the eligibility threshold and assess their consistency as progressively broader birth cohorts were included.

A complementary analysis used non-overlapping annual birth-date intervals to further characterize serological patterns among successive birth cohorts on either side of the vaccination-eligibility cutoff. These analyses were exploratory and did not involve formal regression discontinuity estimation or causal attribution of observed differences to vaccination [41].

Coefficient-specific p-values were calculated using two-sided robust Wald z tests. Overall p-values for categorical variables were obtained using Wald chi-square tests in univariable analyses and joint robust Wald chi-square tests in multivariable analyses. Statistical significance was defined as a two-sided p-value <0.05. No interaction terms were examined. All analyses were performed using Stata/SE version 19.0 (StataCorp LLC, College Station, TX, USA).

### Biochemical characterization of individuals with reactive anti-HAV IgM

To provide additional clinical context for the interpretation of anti-HAV IgM seropositivity, biochemical abnormalities were examined among individuals with at least one reactive anti-HAV IgM result. Biochemical measurements of alanine aminotransferase (ALT), aspartate aminotransferase (AST), and total bilirubin (TB) were performed using Roche Diagnostics clinical chemistry assays (ALTP, ASTP, and Bilirubin Total Gen.3, respectively) on cobas analyzers, following the manufacturer’s instructions [42–44].

The primary assessment used the biochemical thresholds specified in the 2019 Centers for Disease Control and Prevention and Council of State and Territorial Epidemiologists hepatitis A surveillance case definition: ALT >200 U/L and TB ≥3.0 mg/dL [30]. In a complementary assessment, individuals who did not meet either surveillance threshold were evaluated for elevations in both ALT and AST above the sex-specific upper limits of normal specified in the Roche assay method sheets [42,43]. These assessments were used to identify biochemical abnormalities compatible with acute hepatitis, recognizing that IgM reactivity and biochemical abnormalities alone do not establish a clinically confirmed diagnosis of acute hepatitis A [30].

For each individual, the earliest reactive anti-HAV IgM test during the study period was designated as the index test. ALT, AST, and TB measurements recorded from 14 days before through 30 days after the index test were included to capture biochemical abnormalities potentially associated with the same episode of acute illness, allowing for measurements obtained before or after IgM detection. When multiple measurements were available, the highest value within this window was selected separately for each biochemical marker.

The availability of biochemical measurements was assessed, and characteristics of individuals with and without at least one available ALT or TB measurement were compared using Pearson’s chi-square tests. Among individuals with available measurements, the proportions with ALT >200 U/L, TB ≥3.0 mg/dL, or either elevation were calculated. Marker-specific proportions were based on individuals with available measurements for the respective marker, whereas the combined proportion included individuals with at least one available ALT or TB measurement and represented documented elevation in either marker. The complementary assessment identified additional individuals with elevations in both ALT and AST who did not meet either surveillance threshold [30].

### Clinical context of HAV testing

Clinical indications for HAV testing were not recorded in the study database. To contextualize the testing practices underlying the study findings, information was obtained independently from 11 clinicians, including gastroenterologists and hepatologists practicing in Jordan’s public and private healthcare sectors. Their descriptions of the usual indications for total anti-HAV and anti-HAV IgM testing were reviewed and synthesized to identify common testing practices. This information was used to inform the interpretation of the serological findings and was not linked to individual testing records.

Clinicians reported that total anti-HAV testing was performed infrequently and selectively, primarily to assess previous HAV exposure and immune status when such information could inform vaccination or other preventive decisions. Indications included determining vaccination needs among individuals with uncertain infection or vaccination histories, avoiding unnecessary vaccination in those already immune, and, in selected circumstances, assessing immunity following previous infection or vaccination. Other reported indications included assessment of patients with chronic liver disease (including chronic hepatitis B or C, cirrhosis, and autoimmune or metabolic liver disease), liver transplant candidates, travelers to HAV-endemic areas, and individuals with suspected HAV exposure or occupational and other exposure-related risks.

In contrast, anti-HAV IgM testing was reported to be requested primarily to investigate suspected acute or recent HAV infection, particularly among patients presenting with acute hepatitis or liver injury, elevated aminotransferases, or compatible clinical manifestations such as jaundice, fever, nausea, vomiting, fatigue, and abdominal discomfort. Other reported indications included suspected recent HAV exposure, including potential food- or waterborne exposure, and investigation of acute hepatitis of uncertain etiology, including cases in which ultrasonography showed no evidence of biliary obstruction. Clinicians also reported requesting anti-HAV IgM as part of the differential diagnosis of acute viral hepatitis, sometimes alongside testing for other viral infections, including Epstein–Barr virus and cytomegalovirus.

### Ethical approval and reporting guidelines

The institutional review boards at Biolab (ethics approval number: IRB-Bio/7-2024/01) and Weill Cornell Medicine-Qatar (ethics approval number: 2079414-2) approved this retrospective study with a waiver of informed consent. The study was reported in accordance with the Strengthening the Reporting of Observational Studies in Epidemiology (STROBE) guidelines for cross-sectional studies (Supplementary Table S1).

## Results

### Study population

A total of 10,871 individuals underwent at least one anti-HAV test during the study period (Supplementary Figure S1). Of these, 4,409 individuals underwent 4,607 total anti-HAV tests, while 9,090 individuals underwent 9,448 anti-HAV IgM tests.

Table 1 summarizes the characteristics of the study population. Among individuals tested for total anti-HAV, the median age was 27 years (IQR: 22–35), 57.2% were male, and 89.4% were tested at Biolab branches in Amman. Among those tested for anti-HAV IgM, the median age was 26 years (IQR: 22–33), 58.5% were male, and 83.1% were tested at branches in Amman.

**Table 1.** Characteristics and total anti-HAV seroprevalence among individuals tested for total anti-HAV, and characteristics and anti-HAV IgM seropositivity among individuals tested for anti-HAV IgM.

| **Characteristics** | **Total anti-HAV analysis** |  |  |  | **Anti-HAV IgM analysis** |  |  |  |
|  | **N (%)** | **Reactive, n** | **Seroprevalence % (95% CI)<sup>\*</sup>** | **Chi-square p-value** | **N (%)** | **Reactive, n** | **Seropositivity % (95% CI)<sup>\*</sup>** | **Chi-square p-value** |
|---|---|---|---|---|---|---|---|---|
| **Age (years)** |  |  |  | <0.001 |  |  |  | <0.001 |
| 0-9 | 219 (5.0) | 117 | 53.4 (46.8-59.9) |  | 685 (7.5) | 263 | 38.4 (34.8-42.1) |  |
| 10-19 | 402 (9.1) | 264 | 65.7 (60.9-70.1) |  | 1,044 (11.5) | 415 | 39.8 (36.8-42.8) |  |
| 20-29 | 1,995 (45.2) | 806 | 40.4 (38.3-42.6) |  | 3,836 (42.2) | 282 | 7.4 (6.6-8.2) |  |
| 30-39 | 1,017 (23.1) | 596 | 58.6 (55.5-61.6) |  | 2,162 (23.8) | 183 | 8.5 (7.4-9.7) |  |
| 40-49 | 374 (8.5) | 290 | 77.5 (73.0-81.5) |  | 699 (7.7) | 26 | 3.7 (2.6-5.4) |  |
| 50-59 | 233 (5.3) | 207 | 88.8 (84.2-92.3) |  | 321 (3.5) | 7 | 2.2 (1.1-4.4) |  |
| 60-69 | 111 (2.5) | 101 | 91.0 (84.2-95.0) |  | 201 (2.2) | 2 | 1.0 (0.3-3.6) |  |
| 70+ | 58 (1.3) | 55 | 94.8 (85.9-98.2) |  | 142 (1.6) | 1 | 0.7 (0.1-3.9) |  |
| **Sex** |  |  |  | 0.784 |  |  |  | 0.070 |
| Male | 2,524 (57.2) | 1,399 | 55.4 (53.5-57.4) |  | 5,317 (58.5) | 661 | 12.4 (11.6-13.3) |  |
| Female | 1,885 (42.8) | 1,037 | 55.0 (52.8-57.2) |  | 3,773 (41.5) | 518 | 13.7 (12.7-14.9) |  |
| **Testing location** |  |  |  | <0.001 |  |  |  | <0.001 |
| Amman | 3,942 (89.4) | 2,110 | 53.5 (52.0-55.1) |  | 7,558 (83.1) | 670 | 8.9 (8.2-9.5) |  |
| Irbid | 159 (3.6) | 112 | 70.4 (62.9-77.0) |  | 371 (4.1) | 127 | 34.2 (29.6-39.2) |  |
| Zarqa | 118 (2.7) | 75 | 63.6 (54.6-71.7) |  | 549 (6.0) | 184 | 33.5 (29.7-37.6) |  |
| Other governorates<sup>†</sup> | 190 (4.3) | 139 | 73.2 (66.4-79.0) |  | 612 (6.7) | 198 | 32.4 (28.8-36.2) |  |
| **Calendar year of testing** |  |  |  | <0.001 |  |  |  | <0.001 |
| 2010 | 55 (1.2) | 33 | 60.0 (46.8-71.9) |  | 66 (0.7) | 5 | 7.6 (3.3-16.5) |  |
| 2011 | 66 (1.5) | 43 | 65.2 (53.1-75.5) |  | 133 (1.5) | 13 | 9.8 (5.8-16.0) |  |
| 2012 | 44 (1.0) | 27 | 61.4 (46.6-74.3) |  | 240 (2.6) | 35 | 14.6 (10.7-19.6) |  |
| 2013 | 100 (2.3) | 78 | 78.0 (68.9-85.0) |  | 428 (4.7) | 111 | 25.9 (22.0-30.3) |  |
| 2014 | 338 (7.7) | 179 | 53.0 (47.6-58.2) |  | 720 (7.9) | 99 | 13.8 (11.4-16.5) |  |
| 2015 | 296 (6.7) | 169 | 57.1 (51.4-62.6) |  | 817 (9.0) | 90 | 11.0 (9.0-13.3) |  |
| 2016 | 509 (11.5) | 256 | 50.3 (46.0-54.6) |  | 731 (8.0) | 78 | 10.7 (8.6-13.1) |  |
| 2017 | 582 (13.2) | 309 | 53.1 (49.0-57.1) |  | 747 (8.2) | 75 | 10.0 (8.1-12.4) |  |
| 2018 | 462 (10.5) | 273 | 59.1 (54.6-63.5) |  | 812 (8.9) | 217 | 26.7 (23.8-29.9) |  |
| 2019 | 436 (9.9) | 255 | 58.5 (53.8-63.0) |  | 651 (7.2) | 101 | 15.5 (12.9-18.5) |  |
| 2020 | 277 (6.3) | 154 | 55.6 (49.7-61.3) |  | 470 (5.2) | 96 | 20.4 (17.0-24.3) |  |
| 2021 | 495 (11.2) | 239 | 48.3 (43.9-52.7) |  | 741 (8.2) | 162 | 21.9 (19.0-25.0) |  |
| 2022 | 349 (7.9) | 154 | 44.1 (39.0-49.4) |  | 660 (7.3) | 8 | 1.2 (0.6-2.4) |  |
| 2023 | 114 (2.6) | 81 | 71.1 (62.1-78.6) |  | 543 (6.0) | 26 | 4.8 (3.3-6.9) |  |
| 2024 | 148 (3.4) | 100 | 67.6 (59.7-74.6) |  | 621 (6.8) | 49 | 7.9 (6.0-10.3) |  |
| 2025 | 97 (2.2) | 64 | 66.0 (56.1-74.6) |  | 561 (6.2) | 8 | 1.4 (0.7-2.8) |  |
| Jan-May 2026<sup>‡</sup> | 41 (0.9) | 22 | 53.7 (38.7-67.9) |  | 149 (1.6) | 6 | 4.0 (1.9-8.5) |  |
| **Insurance status** |  |  |  | <0.001 |  |  |  | <0.001 |
| Not insured | 2,553 (57.9) | 1,750 | 68.5 (66.7-70.3) |  | 5,582 (61.4) | 1,118 | 20.0 (19.0-21.1) |  |
| Insured | 1,856 (42.1) | 686 | 37.0 (34.8-39.2) |  | 3,508 (38.6) | 61 | 1.7 (1.4-2.2) |  |
| **Encounter type** |  |  |  | <0.001 |  |  |  | <0.001 |
| Outpatient/walk-in | 875 (19.8) | 549 | 62.7 (59.5-65.9) |  | 2,026 (22.3) | 227 | 11.2 (9.9-12.7) |  |
| Physician referral | 3,320 (75.3) | 1,724 | 51.9 (50.2-53.6) |  | 6,685 (73.5) | 868 | 13.0 (12.2-13.8) |  |
| Laboratory referral | 214 (4.9) | 163 | 76.2 (70.0-81.4) |  | 379 (4.2) | 84 | 22.2 (18.3-26.6) |  |
| **Total** | **4,409 (100.0)** | **2,436** | **55.3 (53.8-56.7)** | -- | **9,090 (100.0)** | **1,179** | **13.0 (12.3-13.7)** | -- |

*Abbreviations*: Anti-HAV, antibodies to hepatitis A virus; CI, confidence interval; IgM, immunoglobulin M.
<sup>\*</sup>One test was randomly selected per individual. The 95% CIs were calculated using the Wilson score method.
<sup>†</sup>These include Aqaba, Balqa, Jerash, Karak, Ma’an, Madaba, and Tafilah.
<sup>‡</sup>The final calendar year of testing was truncated at the end of the study period.

Overall, 2,628 individuals underwent testing for both markers, representing 59.6% of those tested for total anti-HAV and 28.9% of those tested for anti-HAV IgM. Testing for both markers was more common among adults aged ≥20 years than among children and adolescents aged 0–19 years. Among individuals tested for total anti-HAV, 62.2% of adults and 43.7% of children and adolescents were also tested for anti-HAV IgM. Conversely, among individuals tested for anti-HAV IgM, 32.0% of adults and 16.0% of children and adolescents were also tested for total anti-HAV (Supplementary Table S2). The median interval between tests for the two markers was 0 days (IQR: 0–0) in both age groups.

### Total anti-HAV seroprevalence and associated factors

#### Descriptive patterns in total anti-HAV seroprevalence

Overall, 2,436 of 4,409 individuals tested for total anti-HAV were reactive, corresponding to a seroprevalence of 55.3% (95% CI: 53.8%–56.7%; Table 1). Seroprevalence varied significantly by age group, testing location, calendar year, insurance status, and encounter type (all p<0.001), but not by sex (p=0.784).

Among adults, total anti-HAV seroprevalence increased steadily with age, from 40.4% among those aged 20–29 years to approximately 90% or higher among those aged ≥50 years (Table 1 and Figure 1A). A complementary pattern was observed across birth cohorts, with seroprevalence remaining consistently high, at approximately 90%, among individuals born before 1970, before declining progressively across successive cohorts born thereafter, reaching 41.0% among those born in 1990–1999 (Figure 2A).

**Figure 1.**
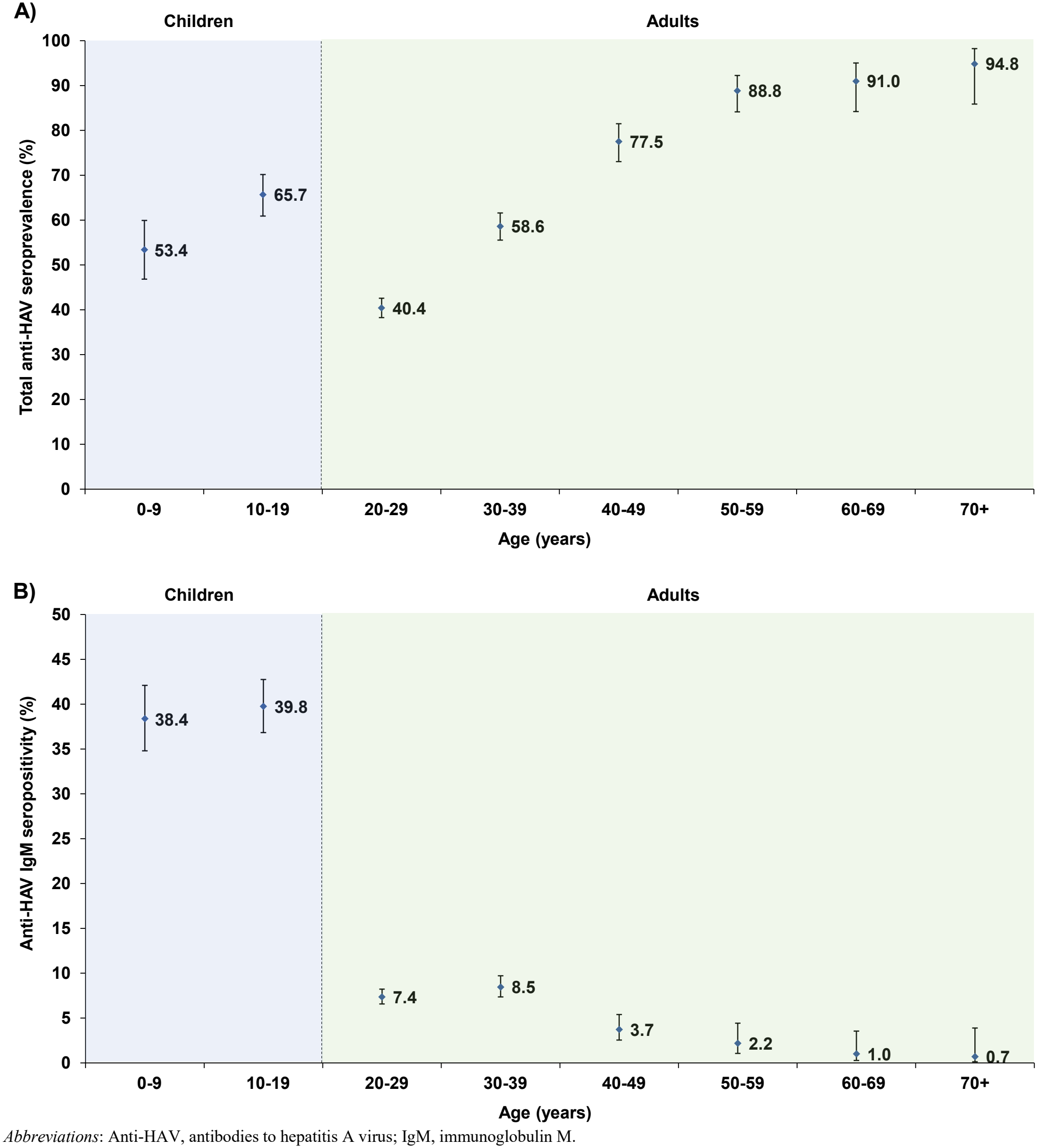
Total anti-HAV seroprevalence (panel A) and anti-HAV IgM seropositivity (panel B) by 10-year age group. Data are presented as prevalence percentages. Error bars indicate corresponding 95% confidence intervals.

**Figure 2.**
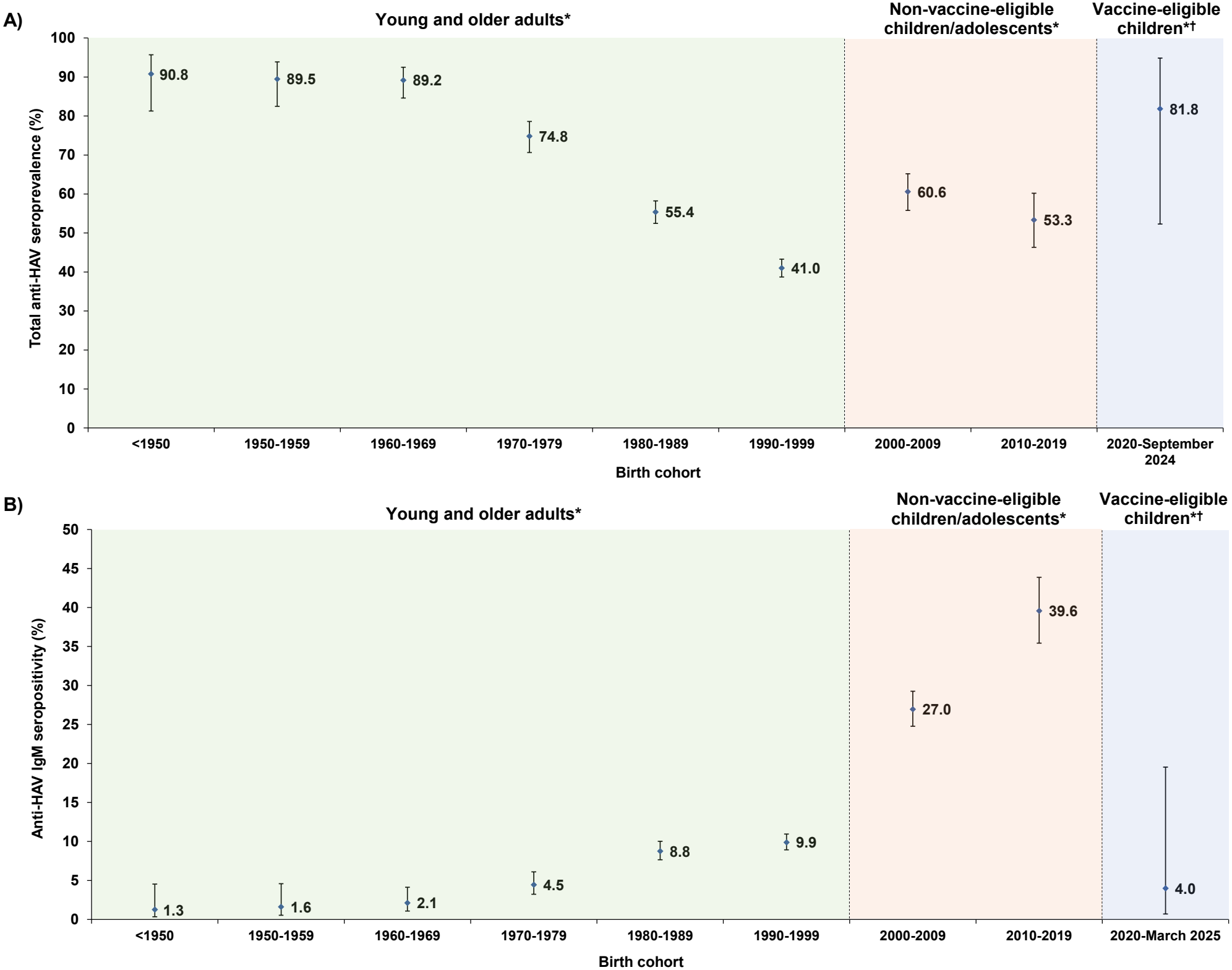
Total anti-HAV seroprevalence (panel A) and anti-HAV IgM seropositivity (panel B) by 10-year birth cohort. Data are presented as prevalence percentages. Error bars indicate corresponding 95% confidence intervals. The final cohort was truncated at the end of the study period. *Abbreviations*: Anti-HAV, antibodies to hepatitis A virus; IgM, immunoglobulin M. *Vaccine-eligible children were defined as those born on or after July 1, 2019 and were aged ≥1 year at the time of testing. Non-vaccine-eligible children and adolescents included individuals aged <20 years who did not meet the HAV vaccine-eligibility criteria, including infants aged <1 year. Young adults were defined as those aged 20–39 years, and older adults as those aged ≥40 years. ^†^The youngest birth cohort in Figure 2 includes children born in 2020 or later, including infants aged <1 year at testing who were not yet eligible for vaccination. In contrast, the vaccine-eligible group in Figure 4 includes children born on or after July 1, 2019, who were aged ≥1 year at testing. Thus, the two groups differ slightly in their composition.

In contrast, total anti-HAV seroprevalence was higher among children and adolescents aged 0– 19 years (53.4%–65.7%) than among young adults aged 20–29 years (40.4%; Table 1 and Figure 1A). This pattern should not be interpreted as indicating greater cumulative past exposure among children, as total anti-HAV detects both IgG and IgM antibodies [33,34]. The substantially higher IgM seropositivity observed among children and adolescents, as described below, suggests that current or recent infection contributed to this pattern. Vaccination-induced antibodies also likely contributed to total anti-HAV reactivity among vaccine-eligible children (Figure 2A).

Seroprevalence was lower among individuals tested at Biolab branches in Amman, Jordan’s capital (53.5%), than among those tested at branches in other governorates (63.6%–73.2%; Table 1). It was also lower among insured than uninsured individuals (37.0% vs. 68.5%). By encounter type, seroprevalence was highest among laboratory referrals (76.2%), followed by outpatient/walk-in testing (62.7%) and physician referrals (51.9%). Across calendar periods, seroprevalence fluctuated moderately, with no pronounced sustained temporal change (Figure 3A).

**Figure 3.**
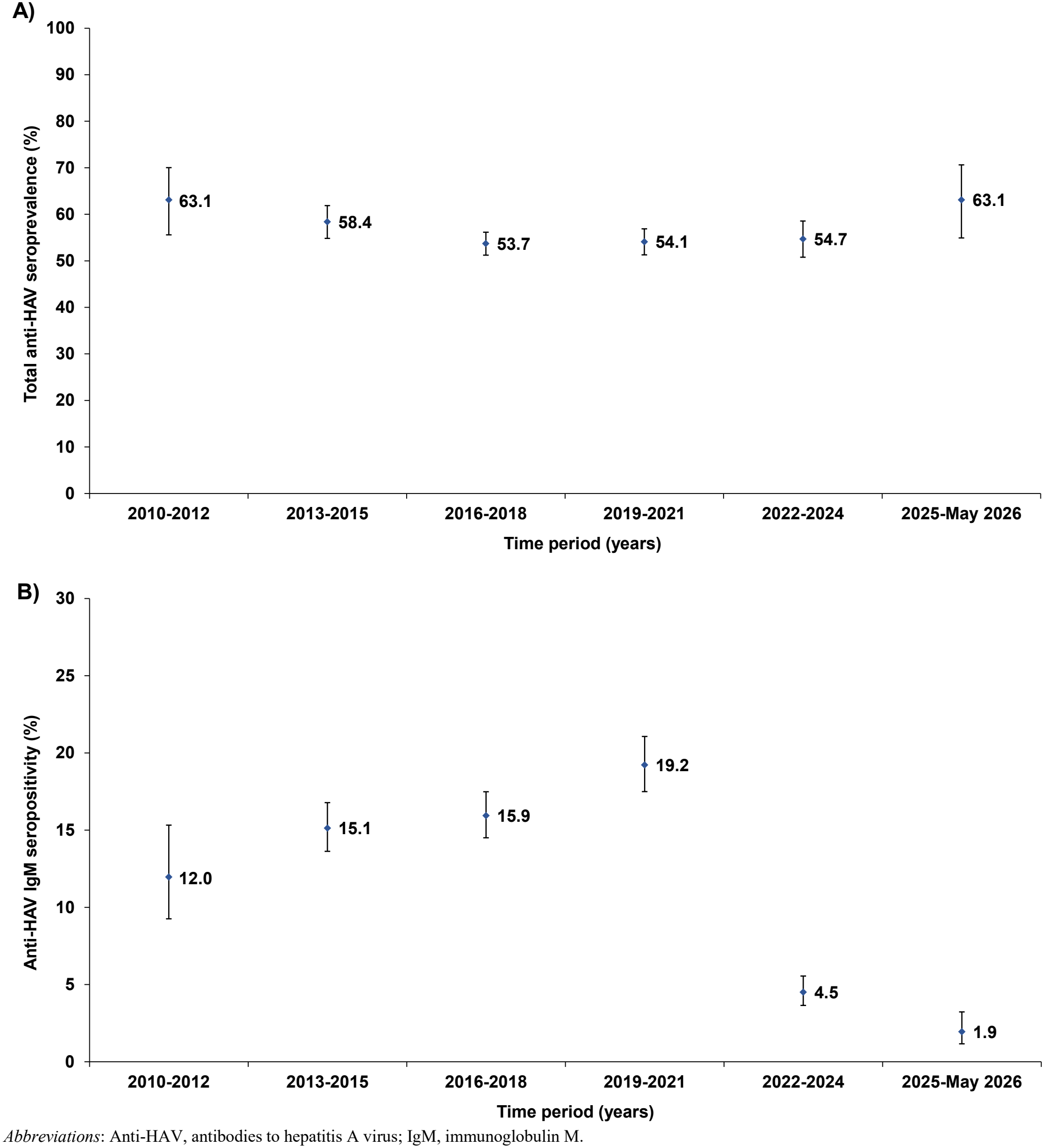
Total anti-HAV seroprevalence (panel A) and anti-HAV IgM seropositivity (panel B) over 3-year intervals. Data are presented as prevalence percentages. Error bars indicate corresponding 95% confidence intervals. The final interval was truncated at the end of the study period.

#### Factors associated with total anti-HAV seroprevalence

The multivariable analyses generally corroborated the descriptive patterns, with broadly consistent findings across the two models (Table 2). Results are presented primarily from model 1, which included calendar year as a categorical variable. Compared with individuals aged 20–29 years, adjusted seroprevalence increased progressively across older adult age groups, with the APR reaching 1.84 (95% CI: 1.67–2.02) among those aged ≥70 years.

**Table 2.** Factors associated with total anti-HAV seroprevalence among individuals with at least one total anti-HAV test result.

| **Characteristics** | **Univariable regression analysis<br>(N=4,409)** |  |  | **Multivariable regression analysis<br>(N=4,409)** |  |  |  |  |  |
|  | **PR (95% CI)<sup>\*</sup>** | **p-value<sup>†</sup>** | **Overall p-value<sup>†</sup>** | **Model 1<sup>‡</sup>** |  |  | **Model 2<sup>‡</sup>** |  |  |
|  |  |  |  | **APR (95% CI)<sup>\*</sup>** | **p-value<sup>†</sup>** | **Overall p-value<sup>†</sup>** | **APR (95% CI)<sup>\*</sup>** | **p-value<sup>†</sup>** | **Overall p-value<sup>†</sup>** |
|---|---|---|---|---|---|---|---|---|---|
| **Age group (years)** |  |  | <0.001 |  |  | <0.001 |  |  | <0.001 |
| 20-29<sup>§</sup> | 1.00 (reference) |  |  | 1.00 (reference) |  |  | 1.00 (reference) |  |  |
| 0-9 | 1.32 (1.16-1.51) | <0.001 |  | 1.02 (0.89-1.18) | 0.772 |  | 1.02 (0.89-1.18) | 0.781 |  |
| 10-19 | 1.63 (1.49-1.78) | <0.001 |  | 1.27 (1.16-1.39) | <0.001 |  | 1.26 (1.15-1.39) | <0.001 |  |
| 30-39 | 1.45 (1.35-1.56) | <0.001 |  | 1.26 (1.17-1.36) | <0.001 |  | 1.26 (1.17-1.35) | <0.001 |  |
| 40-49 | 1.92 (1.78-2.07) | <0.001 |  | 1.57 (1.44-1.70) | <0.001 |  | 1.56 (1.44-1.70) | <0.001 |  |
| 50-59 | 2.20 (2.05-2.36) | <0.001 |  | 1.75 (1.62-1.90) | <0.001 |  | 1.75 (1.62-1.90) | <0.001 |  |
| 60-69 | 2.25 (2.08-2.44) | <0.001 |  | 1.77 (1.61-1.93) | <0.001 |  | 1.76 (1.61-1.93) | <0.001 |  |
| 70+ | 2.35 (2.17-2.54) | <0.001 |  | 1.84 (1.67-2.02) | <0.001 |  | 1.83 (1.67-2.01) | <0.001 |  |
| **Sex** |  |  | 0.784 |  |  | 0.048 |  |  | 0.047 |
| Male | 1.00 (reference) |  |  | 1.00 (reference) |  |  | 1.00 (reference) |  |  |
| Female | 0.99 (0.94-1.05) | 0.784 |  | 0.95 (0.90-1.00) | 0.048 |  | 0.95 (0.90-1.00) | 0.047 |  |
| **Testing location** |  |  | <0.001 |  |  | <0.001 |  |  | <0.001 |
| Amman | 1.00 (reference) |  |  | 1.00 (reference) |  |  | 1.00 (reference) |  |  |
| Irbid | 1.32 (1.19-1.46) | <0.001 |  | 1.24 (1.12-1.37) | <0.001 |  | 1.23 (1.11-1.36) | <0.001 |  |
| Zarqa | 1.19 (1.03-1.37) | 0.016 |  | 1.04 (0.92-1.19) | 0.516 |  | 1.04 (0.92-1.19) | 0.514 |  |
| Other governorates<sup>‖</sup> | 1.37 (1.25-1.50) | <0.001 |  | 1.24 (1.13-1.35) | <0.001 |  | 1.23 (1.13-1.35) | <0.001 |  |
| **Insurance status** |  |  | <0.001 |  |  | <0.001 |  |  | <0.001 |
| Not insured | 1.00 (reference) |  |  | 1.00 (reference) |  |  | 1.00 (reference) |  |  |
| Insured | 0.54 (0.51-0.58) | <0.001 |  | 0.62 (0.58-0.67) | <0.001 |  | 0.62 (0.58-0.67) | <0.001 |  |
| **Encounter type** |  |  | <0.001 |  |  | <0.001 |  |  | <0.001 |
| Outpatient/walk-in | 1.00 (reference) |  |  | 1.00 (reference) |  |  | 1.00 (reference) |  |  |
| Physician referral | 0.83 (0.78-0.88) | <0.001 |  | 1.14 (1.07-1.21) | <0.001 |  | 1.14 (1.07-1.21) | <0.001 |  |
| Laboratory referral | 1.21 (1.11-1.33) | <0.001 |  | 1.19 (1.09-1.32) | <0.001 |  | 1.19 (1.08-1.31) | <0.001 |  |
| **Calendar year of testing<sup>⁋</sup> (categorical)** |  |  | <0.001 |  |  | 0.043 |  |  | -- |
| 2010-2013 | 1.00 (reference) |  |  | 1.00 (reference) |  |  | -- |  |  |
| 2014-2017 | 0.77 (0.71-0.85) | <0.001 |  | 0.98 (0.90-1.08) | 0.737 |  | -- | -- |  |
| 2018-2021 | 0.81 (0.74-0.89) | <0.001 |  | 0.92 (0.84-1.00) | 0.063 |  | -- | -- |  |
| 2022-May 2026<sup>**</sup> | 0.82 (0.74-0.91) | <0.001 |  | 0.92 (0.83-1.02) | 0.103 |  | -- | -- |  |
| **Calendar year of testing<sup>⁋</sup> (continuous)** | 1.00 (0.99-1.00) | 0.385 | 0.385 | -- | -- | -- | 0.99 (0.98-1.00) | 0.028 | 0.028 |

*Abbreviations*: APR, adjusted prevalence ratio; anti-HAV, antibodies to hepatitis A virus; CI, confidence interval; PR, prevalence ratio.
<sup>\*</sup>PRs and APRs were estimated using modified Poisson regression with robust sandwich standard errors, with exponentiated coefficients reported as prevalence ratios.
<sup>†</sup>In both univariable and multivariable analyses, coefficient-specific p-values were obtained using two-sided robust Wald *z* tests. Overall p-values were obtained using the model-reported Wald chi-square tests in univariable analyses and joint robust Wald chi-square tests in multivariable analyses.
<sup>‡</sup>Both multivariable models included age group, sex, testing location, insurance status, encounter type, and calendar year of testing. Calendar year of testing was included as a categorical variable in model 1 and as a continuous variable in model 2.
<sup>§</sup>The 20–29-year age group was selected as the reference category because it represents the youngest adult age group, providing an appropriate baseline for comparisons across age groups.
<sup>‖</sup>Other governorates include Aqaba, Balqa, Jerash, Karak, Ma’an, Madaba, and Tafilah.
<sup>⁋</sup>Calendar year of testing was included as a categorical variable in model 1 and as a continuous variable in model 2.
<sup>\*\*</sup>The final calendar year of testing category was truncated at the end of the study period.

Seroprevalence remained higher among individuals tested in Irbid (APR: 1.24; 95% CI: 1.12– 1.37) and other governorates (APR: 1.24; 95% CI: 1.13–1.35) than in Amman, and lower among insured than uninsured individuals (APR: 0.62; 95% CI: 0.58–0.67). After adjustment, seroprevalence was also modestly lower among females than males (APR: 0.95; 95% CI: 0.90– 1.00; p=0.048), and higher among physician referrals (APR: 1.14; 95% CI: 1.07–1.21) and laboratory referrals (APR: 1.19; 95% CI: 1.09–1.32) than among outpatient/walk-in encounters.

Calendar period showed a modest overall association with seroprevalence in model 1 (p=0.043), although no individual period differed significantly from 2010–2013. Model 2, which included calendar year as a continuous variable, indicated a small overall decline in adjusted seroprevalence over time (APR per year: 0.99; 95% CI: 0.98–1.00; p=0.028).

### Anti-HAV IgM seropositivity and associated factors

#### Descriptive patterns in anti-HAV IgM seropositivity

Overall, 1,179 of 9,090 individuals tested for anti-HAV IgM were reactive, corresponding to a seropositivity of 13.0% (95% CI: 12.3%–13.7%; Table 1). Seropositivity varied significantly by age group, testing location, calendar year, insurance status, and encounter type (all p<0.001), but not by sex (p=0.070).

A striking difference in anti-HAV IgM seropositivity was observed between children and adults. Seropositivity was highest among children and adolescents aged 0–9 years (38.4%) and 10–19 years (39.8%), compared with only 7.4%–8.5% among young adults aged 20–39 years (Table 1 and Figure 1B). Among adults, seropositivity declined progressively with age, reaching 0.7% among those aged ≥70 years. A corresponding pattern was observed across birth cohorts, with seropositivity increasing from approximately 1%–2% among individuals born before 1970 to 27.0% among those born in 2000–2009 and 39.6% among those born in 2010–2019 (Figure 2B).

Geographically, seropositivity was substantially lower among individuals tested at Biolab branches in Amman (8.9%) than among those tested at branches in other governorates (32.4%– 34.2%; Table 1). It was also markedly lower among insured than uninsured individuals (1.7% vs. 20.0%). By encounter type, seropositivity was highest among laboratory referrals (22.2%), followed by physician referrals (13.0%) and outpatient/walk-in testing (11.2%).

Across calendar periods, anti-HAV IgM seropositivity fluctuated between 12.0% and 19.2% during 2010–2021, without a pronounced sustained change (Figure 3B). However, a sharp decline was observed beginning in 2022, following the introduction of routine childhood HAV vaccination on July 1, 2020 [22]. Seropositivity fell from 21.9% in 2021 to 1.2% in 2022 and, despite subsequent fluctuations, remained substantially lower, at 4.5% during 2022–2024 and 1.9% during 2025–May 2026 (Table 1 and Figure 3B).

#### Factors associated with anti-HAV IgM seropositivity

The multivariable analyses generally corroborated the descriptive patterns, with broadly consistent findings across the two models (Table 3). Results are presented primarily from model 1, which included calendar year as a categorical variable. Compared with individuals aged 20–29 years, adjusted seropositivity was substantially higher among children aged 0–9 years (APR: 2.18; 95% CI: 1.88–2.52) and adolescents aged 10–19 years (APR: 2.19; 95% CI: 1.92–2.51). Among adults, adjusted seropositivity declined progressively across older age groups, reaching an APR of 0.05 (95% CI: 0.01–0.34) among those aged ≥70 years.

**Table 3.** Factors associated with anti-HAV IgM seropositivity among individuals with at least one anti-HAV IgM test result.

| **Characteristics** | **Univariable regression analysis<br>(N=9,090)** |  |  | **Multivariable regression analysis<br>(N=9,090)** |  |  |  |  |  |
|  | **PR (95% CI)<sup>\*</sup>** | **p-value<sup>†</sup>** | **Overall p-value<sup>†</sup>** | **Model 1<sup>‡</sup>** |  |  | **Model 2<sup>‡</sup>** |  |  |
|  |  |  |  | **APR (95% CI)<sup>\*</sup>** | **p-value<sup>†</sup>** | **Overall p-value<sup>†</sup>** | **APR (95% CI)<sup>\*</sup>** | **p-value<sup>†</sup>** | **Overall p-value<sup>†</sup>** |
|---|---|---|---|---|---|---|---|---|---|
| **Age group (years)** |  |  | <0.001 |  |  | <0.001 |  |  | <0.001 |
| 20-29<sup>§</sup> | 1.00 (reference) |  |  | 1.00 (reference) |  |  | 1.00 (reference) |  |  |
| 0-9 | 5.22 (4.51-6.05) | <0.001 |  | 2.18 (1.88-2.52) | <0.001 |  | 2.29 (1.98-2.65) | <0.001 |  |
| 10-19 | 5.41 (4.72-6.19) | <0.001 |  | 2.19 (1.92-2.51) | <0.001 |  | 2.27 (1.98-2.60) | <0.001 |  |
| 30-39 | 1.15 (0.96-1.38) | 0.122 |  | 0.80 (0.67-0.95) | 0.011 |  | 0.79 (0.66-0.94) | 0.007 |  |
| 40-49 | 0.51 (0.34-0.75) | 0.001 |  | 0.29 (0.19-0.43) | <0.001 |  | 0.29 (0.20-0.44) | <0.001 |  |
| 50-59 | 0.30 (0.14-0.62) | 0.001 |  | 0.17 (0.08-0.35) | <0.001 |  | 0.17 (0.08-0.35) | <0.001 |  |
| 60-69 | 0.14 (0.03-0.54) | 0.005 |  | 0.07 (0.02-0.28) | <0.001 |  | 0.07 (0.02-0.26) | <0.001 |  |
| 70+ | 0.10 (0.01-0.68) | 0.019 |  | 0.05 (0.01-0.34) | 0.002 |  | 0.05 (0.01-0.33) | 0.002 |  |
| **Sex** |  |  | 0.070 |  |  | 0.640 |  |  | 0.594 |
| Male | 1.00 (reference) |  |  | 1.00 (reference) |  |  | 1.00 (reference) |  |  |
| Female | 1.10 (0.99-1.23) | 0.070 |  | 1.02 (0.93-1.12) | 0.640 |  | 1.03 (0.93-1.13) | 0.594 |  |
| **Testing location** |  |  | <0.001 |  |  | <0.001 |  |  | <0.001 |
| Amman | 1.00 (reference) |  |  | 1.00 (reference) |  |  | 1.00 (reference) |  |  |
| Irbid | 3.86 (3.30-4.52) | <0.001 |  | 2.21 (1.91-2.56) | <0.001 |  | 2.39 (2.06-2.78) | <0.001 |  |
| Zarqa | 3.78 (3.29-4.34) | <0.001 |  | 1.63 (1.43-1.85) | <0.001 |  | 1.63 (1.43-1.86) | <0.001 |  |
| Other governorates<sup>‖</sup> | 3.65 (3.19-4.18) | <0.001 |  | 1.98 (1.74-2.25) | <0.001 |  | 2.20 (1.94-2.49) | <0.001 |  |
| **Insurance status** |  |  | <0.001 |  |  | <0.001 |  |  | <0.001 |
| Not insured | 1.00 (reference) |  |  | 1.00 (reference) |  |  | 1.00 (reference) |  |  |
| Insured | 0.09 (0.07-0.11) | <0.001 |  | 0.13 (0.10-0.17) | <0.001 |  | 0.11 (0.08-0.15) | <0.001 |  |
| **Encounter type** |  |  | <0.001 |  |  | <0.001 |  |  | <0.001 |
| Outpatient/walk-in | 1.00 (reference) |  |  | 1.00 (reference) |  |  | 1.00 (reference) |  |  |
| Physician referral | 1.16 (1.01-1.33) | 0.035 |  | 1.56 (1.37-1.79) | <0.001 |  | 1.63 (1.43-1.87) | <0.001 |  |
| Laboratory referral | 1.98 (1.58-2.48) | <0.001 |  | 1.17 (0.96-1.42) | 0.114 |  | 1.26 (1.04-1.54) | 0.018 |  |
| **Calendar year of testing<sup>⁋</sup> (categorical)** |  |  | <0.001 |  |  | <0.001 |  |  |  |
| 2010-2013 | 1.00 (reference) |  |  | 1.00 (reference) |  |  | -- |  | -- |
| 2014-2017 | 0.60 (0.51-0.71) | <0.001 |  | 0.80 (0.68-0.93) | 0.004 |  | -- | -- |  |
| 2018-2021 | 1.14 (0.97-1.33) | 0.102 |  | 1.05 (0.90-1.21) | 0.533 |  | -- | -- |  |
| 2022-May 2026<sup>**</sup> | 0.20 (0.16-0.26) | <0.001 |  | 0.43 (0.34-0.55) | <0.001 |  | -- | -- |  |
| **Calendar year of testing<sup>⁋</sup> (continuous)** | 0.94 (0.93-0.95) | <0.001 | <0.001 | -- | -- | -- | 0.97 (0.96-0.99) | <0.001 | <0.001 |

*Abbreviations*: APR, adjusted prevalence ratio; anti-HAV, antibodies to hepatitis A virus; CI, confidence interval; IgM, immunoglobulin M; PR, prevalence ratio.
<sup>\*</sup>PRs and APRs were estimated using modified Poisson regression with robust sandwich standard errors, with exponentiated coefficients reported as prevalence ratios.
<sup>†</sup>In both univariable and multivariable analyses, coefficient-specific p-values were obtained using two-sided robust Wald *z* tests. Overall p-values were obtained using the model-reported Wald chi-square tests in univariable analyses and joint robust Wald chi-square tests in multivariable analyses.
<sup>‡</sup>Both multivariable models included age group, sex, testing location, insurance status, encounter type, and calendar year of testing. Calendar year of testing was included as a categorical variable in model 1 and as a continuous variable in model 2.
<sup>§</sup>The 20–29-year age group was selected as the reference category because it represents the youngest adult age group, providing an appropriate baseline for comparisons across age groups.
<sup>‖</sup>Other governorates include Aqaba, Balqa, Jerash, Karak, Ma’an, Madaba, and Tafilah.
<sup>⁋</sup>Calendar year of testing was included as a categorical variable in model 1 and as a continuous variable in model 2.
<sup>\*\*</sup>The final calendar-year category was truncated at the end of the study period.

The geographic differences persisted after adjustment, with higher seropositivity among individuals tested in Irbid (APR: 2.21; 95% CI: 1.91–2.56), Zarqa (APR: 1.63; 95% CI: 1.43–1.85), and other governorates (APR: 1.98; 95% CI: 1.74–2.25) compared with Amman. Seropositivity was also substantially lower among insured than uninsured individuals (APR: 0.13; 95% CI: 0.10–0.17) and higher among physician referrals than outpatient/walk-in encounters (APR: 1.56; 95% CI: 1.37–1.79). The association with laboratory referral was not statistically significant in model 1 (APR: 1.17; 95% CI: 0.96–1.42), although it reached significance in model 2 (APR: 1.26; 95% CI: 1.04–1.54).

Adjusted anti-HAV IgM seropositivity showed relatively modest variation across the earlier calendar periods, followed by a pronounced decline beginning in 2022, after the introduction of routine childhood HAV vaccination on July 1, 2020 [22]. During 2022–May 2026, adjusted seropositivity was 57% lower than in 2010–2013 (APR: 0.43; 95% CI: 0.34–0.55). Model 2 further demonstrated a clear and statistically significant overall declining temporal trend (APR per year: 0.97; 95% CI: 0.96–0.99; p<0.001).

### Serological patterns associated with childhood HAV vaccination eligibility

A distinct serological pattern was observed among vaccine-eligible children, characterized by high total anti-HAV seroprevalence and low anti-HAV IgM seropositivity (Figure 4). Total anti-HAV seroprevalence was 84.6% among vaccine-eligible children, compared with 60.9% among non-vaccine-eligible children and adolescents and 46.6% among young adults. Notably, seroprevalence among vaccine-eligible children was comparable to that among older adults (84.2%; Figure 4A). In contrast, anti-HAV IgM seropositivity was markedly lower among vaccine-eligible children (3.9%) than among non-vaccine-eligible children and adolescents (39.8%) and young adults (7.8%), approaching the low level observed among older adults (2.6%; Figure 4B).

**Figure 4.**
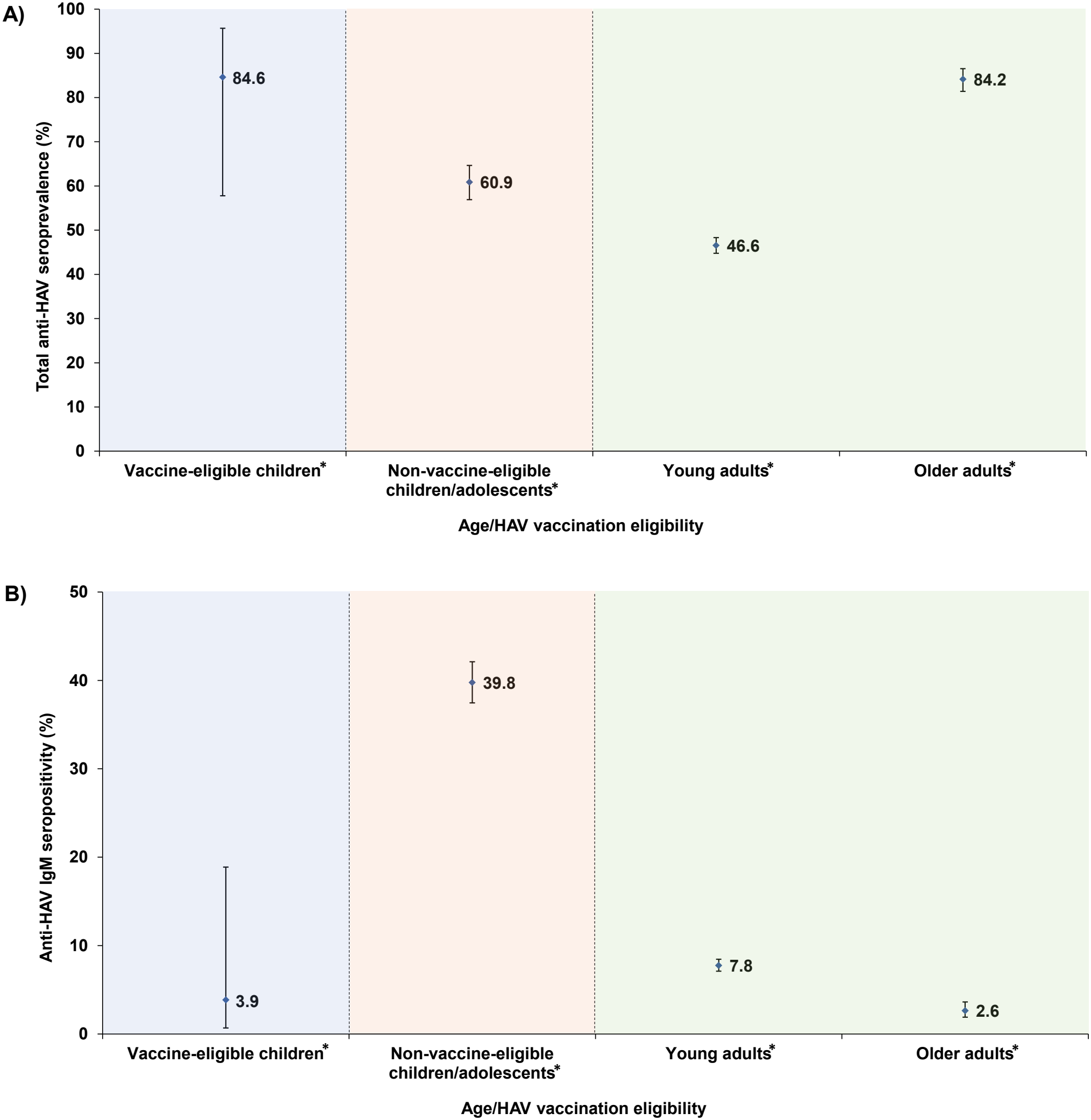
Total anti-HAV seroprevalence (panel A) and anti-HAV IgM seropositivity (panel B) by age and HAV vaccination eligibility group. Data are presented as prevalence percentages. Error bars indicate corresponding 95% confidence intervals. *Abbreviations*: Anti-HAV, antibodies to hepatitis A virus; IgM, immunoglobulin M. *Vaccine-eligible children were defined as those born on or after July 1, 2019 and were aged ≥1 year at the time of testing. Non-vaccine-eligible children and adolescents included individuals aged <20 years who did not meet the vaccine-eligibility criteria, including infants aged <1 year. Young adults were defined as those aged 20–39 years, and older adults as those aged ≥40 years.

These contrasting patterns were also evident across birth cohorts, with total anti-HAV seroprevalence reaching 81.8% among those born in 2020 or later, approaching the approximately 90% observed among those born before 1970, while IgM seropositivity was only 4.0% among the youngest birth cohorts (Figure 2).

More focused analyses around the July 1, 2019 vaccination-eligibility birth-date cutoff further demonstrated these contrasting patterns (Figure 5). Across cumulative birth-date intervals extending one to five years on either side of the cutoff, total anti-HAV seroprevalence ranged from 34.0% to 39.4% among children born before the cutoff, compared with 71.4%–81.8% among those born on or after it (Figure 5A). Conversely, anti-HAV IgM seropositivity ranged from 7.7% to 29.1% before the cutoff, compared with 3.3%–9.1% after it (Figure 5B).

**Figure 5.**
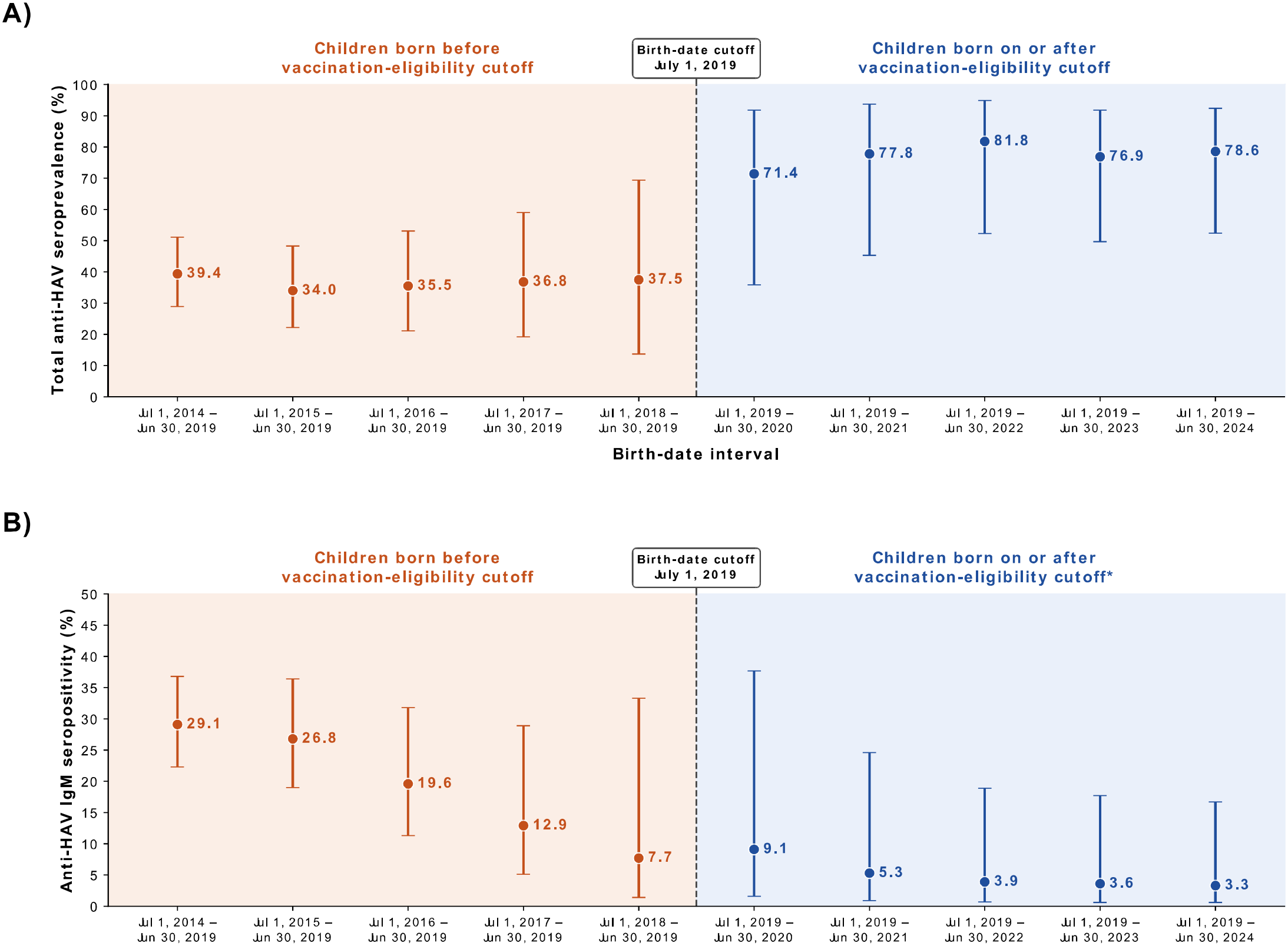
HAV serological patterns around the childhood vaccination-eligibility birth-date cutoff using cumulative birth-date intervals. Total anti-HAV seroprevalence (panel A) and anti-HAV IgM seropositivity (panel B) were assessed across overlapping cumulative birth-date intervals extending one to five years before and after the July 1, 2019 cutoff. Error bars indicate 95% confidence intervals. *Abbreviations*: Anti-HAV, antibodies to hepatitis A virus; IgM, immunoglobulin M. *Among children born on or after the July 1, 2019 cutoff, only one individual had a reactive anti-HAV IgM result in the non-overlapping annual birth-date analysis (Supplementary Figure S2). Consequently, IgM seropositivity in the cumulative post-cutoff intervals shown here reflects this single reactive individual.

Complementary analyses using non-overlapping annual birth-date intervals also showed a pattern of higher total anti-HAV seroprevalence and lower IgM seropositivity among cohorts born after the cutoff, although estimates for many of these intervals were imprecise because of small sample sizes (Supplementary Figure S2).

Complementing these serological findings, national surveillance data [32] showed that the mean annual number of notified HAV cases declined from 340 in 2015–2019 to 163 in 2021–2025, excluding the vaccination-introduction year of 2020 (Supplementary Figure S3).

### Biochemical evidence of acute hepatitis among individuals with reactive anti-HAV IgM

Among 1,186 individuals with at least one reactive anti-HAV IgM result, 222 (18.7%) had ALT or TB measurements available within the prespecified window, allowing assessment of biochemical abnormalities consistent with acute hepatitis. Individuals with available measurements were generally older, more frequently tested in Amman, more often insured, and more commonly classified as outpatient/walk-in encounters (Supplementary Table S3).

Among individuals with available measurements for the respective markers, 180 of 210 (85.7%) had ALT >200 U/L, and 127 of 191 (66.5%) had TB ≥3.0 mg/dL, based on the biochemical thresholds specified in the 2019 hepatitis A surveillance case definition [30] (Supplementary Table S4). Overall, 190 of 222 individuals (85.6%) with at least one available biochemical measurement exceeded either threshold, providing supporting evidence of biochemical abnormalities compatible with acute hepatitis among IgM-reactive individuals.

In a complementary assessment using the reference ranges specified in the Roche assay method sheets for ALT [42] and AST [43], eight (25.0%) of the 32 individuals who did not meet either surveillance threshold [30] had elevations in both enzymes. Among these eight individuals, ALT and AST levels exceeded their respective upper limits of normal by medians of 3.5-fold (IQR: 2.5–5.0) and 1.6-fold (IQR: 1.3–1.9), respectively. Although AST is less liver-specific than ALT because it is also present in extrahepatic tissues, both enzymes are established markers of hepatocellular injury [45]. Including these additional eight individuals increased the overall proportion with biochemical abnormalities compatible with acute hepatitis to 89.2% (198 of 222).

## Discussion

The first finding of this study is evidence of a substantial epidemiological transition in HAV exposure in Jordan over successive generations. Total anti-HAV seroprevalence was consistently around 90% among individuals born before 1970, suggesting historically intense HAV transmission and widespread acquisition of natural immunity. In contrast, seroprevalence declined progressively across successive adult birth cohorts born after 1970, reaching only 41.0% among those born in 1990–1999. This pronounced generational pattern suggests a substantial and sustained decline in the historical force of infection, with successive generations experiencing progressively lower levels of natural HAV exposure.

This finding is consistent with earlier studies in Jordan documenting nearly universal HAV exposure during childhood in the 1980s, followed by substantially lower age-specific seroprevalence in studies conducted in 2008 and 2020–2021 [15,17,18]. This epidemiological transition was likely driven by improvements in socioeconomic conditions [13], together with advances in sanitation, access to safe drinking water, and hygiene practices [5–7]. Similar transitions have been observed in some countries of the MENA region [10–12], as well as in other regions experiencing rapid socioeconomic development [5,8]. An important consequence of this transition is the increasing proportion of adolescents and young adults who remain susceptible to HAV infection, at ages when infection is more likely to result in clinically apparent and potentially severe disease [5–7].

The most striking finding of this study is the rapid emergence of a strong and consistent serological signature of childhood HAV vaccination impact, within only a few years of its introduction in Jordan on July 1, 2020. This signature was evident across multiple complementary analyses, including comparisons by age, vaccination eligibility, birth cohort, and birth-date intervals around the vaccination-eligibility cutoff. All demonstrated a consistent pattern of substantially higher total anti-HAV seroprevalence alongside markedly lower IgM seropositivity among vaccine-eligible children. For example, total anti-HAV seroprevalence reached 84.6% among vaccine-eligible children, compared with 60.9% among non-vaccine-eligible children and adolescents, while IgM seropositivity was only 3.9%, compared with 39.8%. Remarkably, total anti-HAV seroprevalence among vaccine-eligible children approached that among older adults (84.2%), whose immunity was acquired through natural infection over their lifetimes.

The findings also reveal a striking serological signature suggesting that childhood HAV vaccination has already generated substantial indirect protection beyond directly eligible children. Anti-HAV IgM seropositivity declined sharply from 21.9% in 2021 to only 1.2% in 2022 and remained substantially lower thereafter. A separate Jordanian study reported a similar decline in IgM seropositivity, from 31.3% in 2021 to 4.1% in 2022 [19]. In our study, multivariable analysis further corroborated this pronounced decline, with adjusted IgM seropositivity 57% lower during 2022–May 2026 than in the early study period. The magnitude and rapidity of this decline are particularly remarkable given that routine vaccination targeted only the youngest birth cohorts, representing a small proportion of the population, whereas most individuals tested in this study were adults who were not eligible for routine vaccination. This pattern is suggestive of reduced HAV circulation across the wider population, consistent with a substantial indirect vaccination effect.

Similar rapid and substantial population-level impacts have been documented following childhood HAV vaccination in other countries. In Israel, routine toddler vaccination introduced in 1999 was followed within three to five years by a reduction of at least 95% in overall hepatitis A incidence and a 91% reduction among adults aged 15–44 years, compared with the 1993–1998 baseline [46]. In the United States, following the expansion of routine childhood vaccination recommendations in 1999, hepatitis A incidence by 2003 had declined by 87% among children aged 2–18 years and 69% among adults, compared with the 1990–1997 baseline [47]. In Argentina, universal childhood vaccination introduced in 2005 was followed within two years by an 88% reduction in overall hepatitis A incidence and a 79% reduction among adults aged 15–49 years, compared with the 1998–2002 baseline [48].

Taken together, the findings of this study and these international experiences point to a striking and recurring feature of childhood HAV vaccination: substantial herd protection can emerge remarkably rapidly, with reductions in HAV circulation extending across the wider population, beyond the birth cohorts directly targeted for vaccination.

The potential for such rapid population-wide protection further supports Jordan’s decision to introduce routine childhood HAV vaccination. The serological patterns also suggest that Jordan’s epidemiological transition may already have progressed toward low or very low HAV endemicity, with total anti-HAV seroprevalence of only 40.4% among adults aged 20–29 years, broadly consistent with the WHO criterion of less than 50% seropositivity by age 30 for very low endemicity [2]. Although WHO recommends considering targeted vaccination of high-risk groups in low- and very-low-endemicity settings [2], the rapid emergence of vaccination-associated serological changes and evidence of indirect population-level protection provide a strong rationale for maintaining routine childhood vaccination in Jordan. Prematurely replacing routine childhood vaccination with targeted vaccination alone could jeopardize the emerging gains in HAV transmission control. Nationally representative age-specific serosurveys, vaccination-coverage data, and population-based hepatitis A surveillance would provide a stronger basis for evaluating the longer-term impact of the vaccination program and guiding future vaccination policy.

A further rationale for maintaining routine childhood HAV vaccination is that the serological findings suggest children and adolescents play a central role in sustaining HAV transmission in Jordan. Anti-HAV IgM seropositivity approached 40% among those aged <20 years, compared with approximately 7%–9% among young adults and progressively lower levels at older ages, suggesting that recent infections remain disproportionately concentrated in younger age groups. Children can contribute substantially to HAV transmission through frequent close contact within households and childcare settings, where less-developed hygiene practices may facilitate fecal–oral spread [5–7]. Moreover, HAV infection in younger children is often asymptomatic or goes unrecognized, facilitating transmission to other household and community contacts [5,7]. Routine childhood vaccination therefore targets a population likely to contribute disproportionately to HAV circulation, helping explain how vaccinating a relatively small proportion of the population can rapidly generate substantial indirect protection across the wider population.

Several additional findings help contextualize the serological patterns. Information provided by Jordanian clinicians indicates that anti-HAV IgM testing is primarily requested when recent infection is suspected, whereas total anti-HAV testing is mainly used to assess immune status, including among individuals with chronic liver disease or other indications for vaccination. These differing clinical purposes may help explain the high IgM seropositivity among tested children and the contrasting patterns observed between the two markers. Importantly, among IgM-reactive individuals with available biochemical measurements, 85.6% had elevated ALT or TB levels compatible with acute hepatitis, supporting the clinical relevance of IgM reactivity in this subset.

Other notable findings highlight differences in healthcare access, testing practices, and exposure patterns. Lower seropositivity among insured individuals, particularly for IgM, may reflect more frequent testing of individuals with lower clinical suspicion when costs are covered, whereas uninsured individuals may be tested primarily when clinical suspicion is greater. Higher seropositivity among laboratory referrals may reflect Biolab’s role as a reference laboratory receiving selected specimens for specialized or confirmatory testing. Physician referrals may similarly reflect greater clinical suspicion, although some outpatient/walk-in encounters may also involve individuals advised to undergo testing by a physician without a formal referral. Lower seropositivity in Amman may reflect better socioeconomic and sanitation conditions and broader access to testing, whereas testing in other governorates may be more selective. Finally, the slightly lower adjusted total anti-HAV seroprevalence among females may reflect greater time spent outside the household by males, both during childhood and adulthood, potentially increasing their exposure to HAV, although the observed difference was small.

This study has limitations. It relied on retrospective records from a private laboratory network rather than a population-based sample. HAV testing was performed for diverse clinical and preventive purposes, and the resulting estimates may not reflect seroprevalence or recent infection patterns in the general population of Jordan. Information on individual testing indications, symptoms, clinical diagnoses, socioeconomic characteristics, and exposure histories was unavailable, limiting adjustment for selection and confounding. Input from practicing clinicians provided useful context regarding testing practices but could not establish the indications for individual tests. Changes over time in healthcare utilization, testing practices, referral patterns, and the composition of the tested population may also have influenced observed trends. Although Biolab operates across multiple governorates, testing was concentrated in Amman, and recorded testing location did not necessarily correspond to residence, limiting the interpretation of geographic differences [26,29].

Individual vaccination histories and vaccination coverage data were unavailable, and vaccination eligibility was inferred from birth date and age at testing rather than confirmed vaccine receipt. Moreover, total anti-HAV testing could not distinguish vaccine-induced immunity from immunity acquired through natural infection [33,34,36,37]. The birth-date cutoff analyses were exploratory and did not constitute a formal regression discontinuity analysis, while small sample sizes in some recent birth cohorts limited precision. Consequently, although the findings provide strong serological evidence suggestive of vaccination impact, they cannot establish vaccine effectiveness or causally attribute the observed changes to vaccination. Furthermore, IgM seropositivity is an indirect marker of recent infection rather than a direct measure of population incidence.

Finally, anti-HAV IgM reactivity may occasionally reflect persistent antibodies following infection, transient antibody responses to recent vaccination, or false-positive results [36,49–51]. Biochemical measurements were available for only 18.7% of individuals with reactive IgM, and those with available measurements differed systematically from those without, limiting the generalizability of the biochemical findings. Although laboratory testing relied on validated assays with high diagnostic performance, occasional false-positive or false-negative results remain possible. Different total anti-HAV assays were used over the study period, potentially affecting temporal comparability, although the same IgM assay was used throughout. Finally, despite individual-level linkage of repeat tests through unique patient identifiers, occasional duplicate registrations cannot be entirely excluded, although Biolab’s automated identification and alert procedures likely minimized this possibility [27,52].

This study has strengths. It draws on a large individual-level laboratory database spanning more than 16 years, encompassing periods before and after the introduction of routine childhood HAV vaccination in Jordan. Standardized laboratory procedures, validated assays, and electronic records with patient-level linkage enabled reliable characterization of serological patterns while minimizing overrepresentation of individuals undergoing repeated testing. A particular strength is the complementary assessment of total anti-HAV seroprevalence and IgM seropositivity, providing distinct perspectives on historical HAV exposure, immune status, and recent infection activity.

The integration of multiple epidemiological analyses across age groups, birth cohorts, calendar periods, vaccination-eligibility categories, and birth-date intervals around the vaccination-eligibility cutoff enabled a comprehensive assessment of the epidemiological transition and provided converging evidence of emerging vaccination-associated effects. Multivariable analyses further strengthened the assessment of temporal trends and associated factors, while biochemical characterization of IgM-reactive individuals and information obtained from practicing clinicians provided additional clinical context. To our knowledge, this study represents one of the most comprehensive assessments of HAV epidemiology in the MENA region to date, providing valuable evidence to inform vaccination policy and strengthen HAV surveillance.

### Conclusions

In conclusion, this study reveals a striking and rapidly emerging serological signature of childhood HAV vaccination impact in Jordan, with substantially higher total anti-HAV seroprevalence and markedly lower IgM seropositivity among vaccine-eligible children, alongside evidence suggesting substantial indirect protection across the wider population. The findings also document a profound epidemiological transition, characterized by declining natural HAV exposure across successive generations and increasing susceptibility among younger adults. Together, these findings strongly support maintaining routine childhood vaccination and strengthening surveillance to monitor vaccination impact and the evolving epidemiology of HAV in Jordan.

## Acknowledgements

The authors gratefully acknowledge the 11 clinicians from Jordan’s public and private healthcare sectors for their valuable insights into the clinical indications and practices of hepatitis A virus testing: Dr. Maysam Akroush, Dr. Yazan Btoush, Dr. Fares Hamdan, Dr. Wasim Hammoudeh, Dr. Anwar Jarad, Dr. Samer Jebrin, Dr. Khaldoun Khirfan, Dr. Mohamed Rashid, Dr. Lawrence Rosan, Dr. Feras Zureikat, and Dr. Nael Zureikat. The authors also acknowledge the dedicated administration, departments, and staff at Biolab Diagnostic Laboratories for their diligent efforts and contributions that made this study possible. The authors acknowledge the infrastructure support provided by the Biostatistics, Epidemiology, and Biomathematics Research Core at Weill Cornell Medicine-Qatar. Hiam Chemaitelly gratefully acknowledges salary support from the Junior Faculty Transition to Independence Program at Weill Cornell Medicine-Qatar and the L’Oréal-UNESCO For Women in Science Middle East Regional Young Talents Program.

## Author contributions

CRediT: **Issa Abu-Dayyeh**: Conceptualization, Data curation, Investigation, Methodology, Visualization, Writing – review & editing. **Layan Sukik**: Data curation, Investigation, Formal analysis, Methodology, Visualization, Writing – original draft, Writing – review & editing. **Ahmad Al-Tibi**: Data curation, Investigation, Methodology, Writing – review & editing. **Mohammad Ghunaim**: Data curation, Software, Writing – review & editing. **Thaer Hasan**: Data curation, Software, Writing – review & editing. **Hiam Chemaitelly**: Writing – review & editing. **Amid Abdelnour**: Writing – review & editing. **Laith J. Abu-Raddad**: Conceptualization, Formal analysis, Funding acquisition, Methodology, Supervision, Visualization, Writing – original draft, Writing – review & editing. All authors have read and approved the final manuscript.

## Data availability

The dataset used in this study is the property of Biolab Diagnostic Laboratories and was provided to the researchers for scientific research purposes under a restricted-access agreement that prohibits public release or sharing with third parties. The raw data are not publicly available because of data privacy requirements. Access may be granted upon reasonable request, subject to approval by Biolab Diagnostic Laboratories and restrictions to protect patient confidentiality. Requests should be directed to Dr. Issa Abu-Dayyeh at Biolab Diagnostic Laboratories. Aggregate data are available in the manuscript and its Supplementary Material.

## Use of artificial intelligence tools

ChatGPT and Claude were used to assist with grammar verification, phrasing refinement, and fine-detail checks for typographical errors and consistency. The authors thoroughly reviewed and edited the text and take full responsibility for its accuracy and quality.

## Supplementary Material

**Figure S1.**
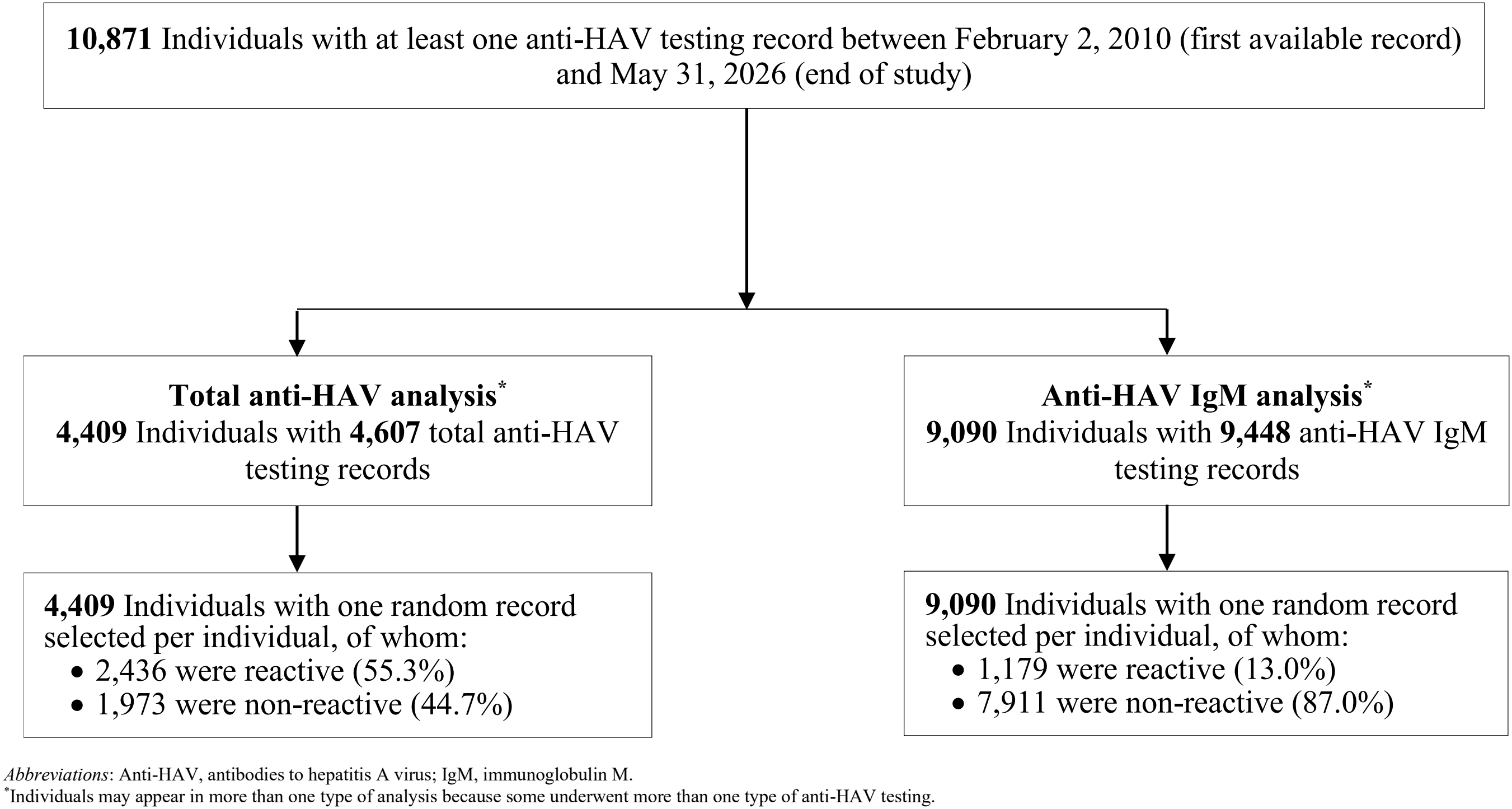
Flowchart describing the population selection process.

**Figure S2.**
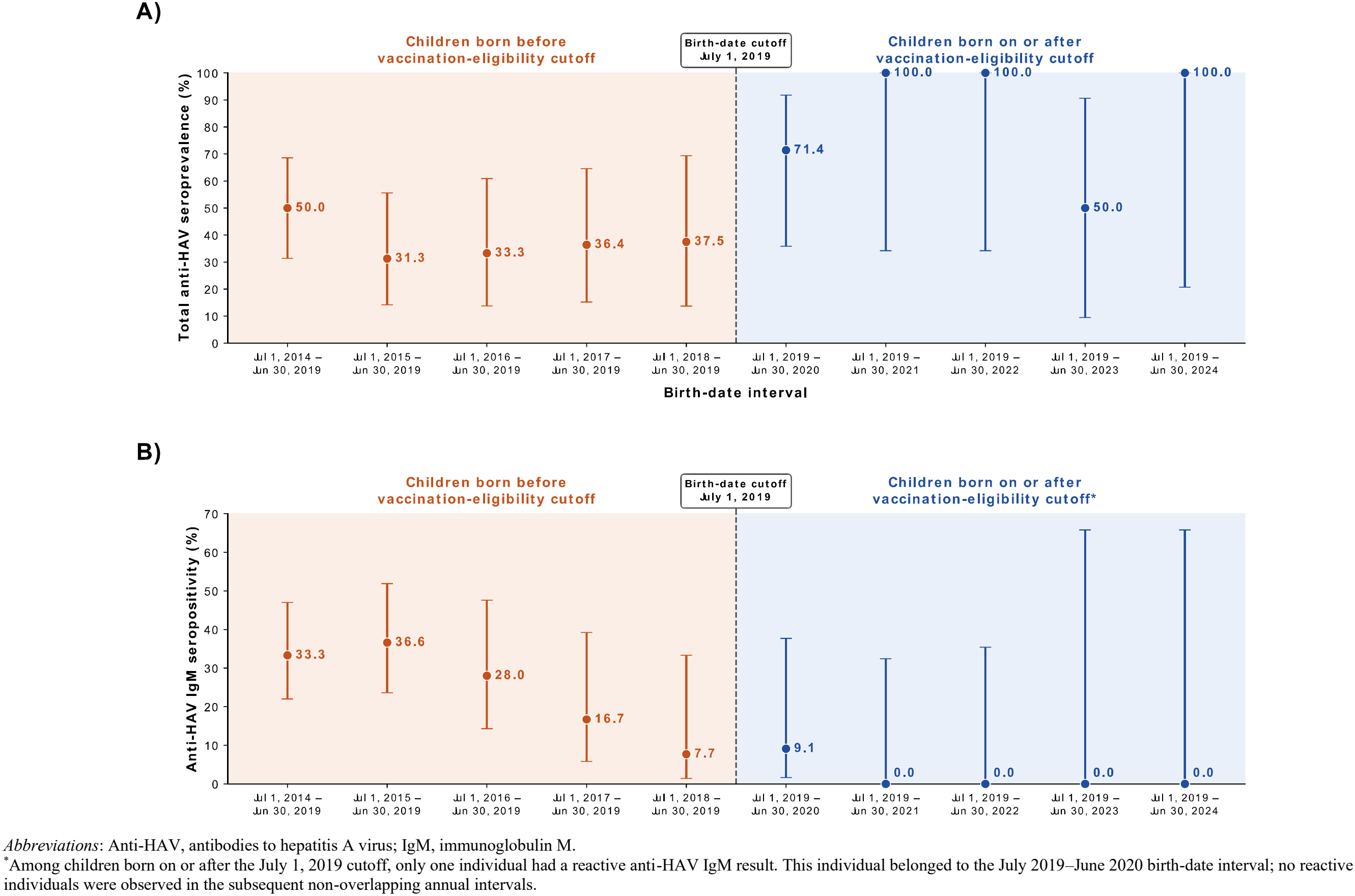
HAV serological patterns around the childhood vaccination-eligibility birth-date cutoff using annual birth-date intervals. Total anti-HAV seroprevalence (panel A) and anti-HAV IgM seropositivity (panel B) were assessed across non-overlapping annual birth-date intervals before and after the July 1, 2019 cutoff. Error bars indicate 95% confidence intervals.

**Figure S3.**
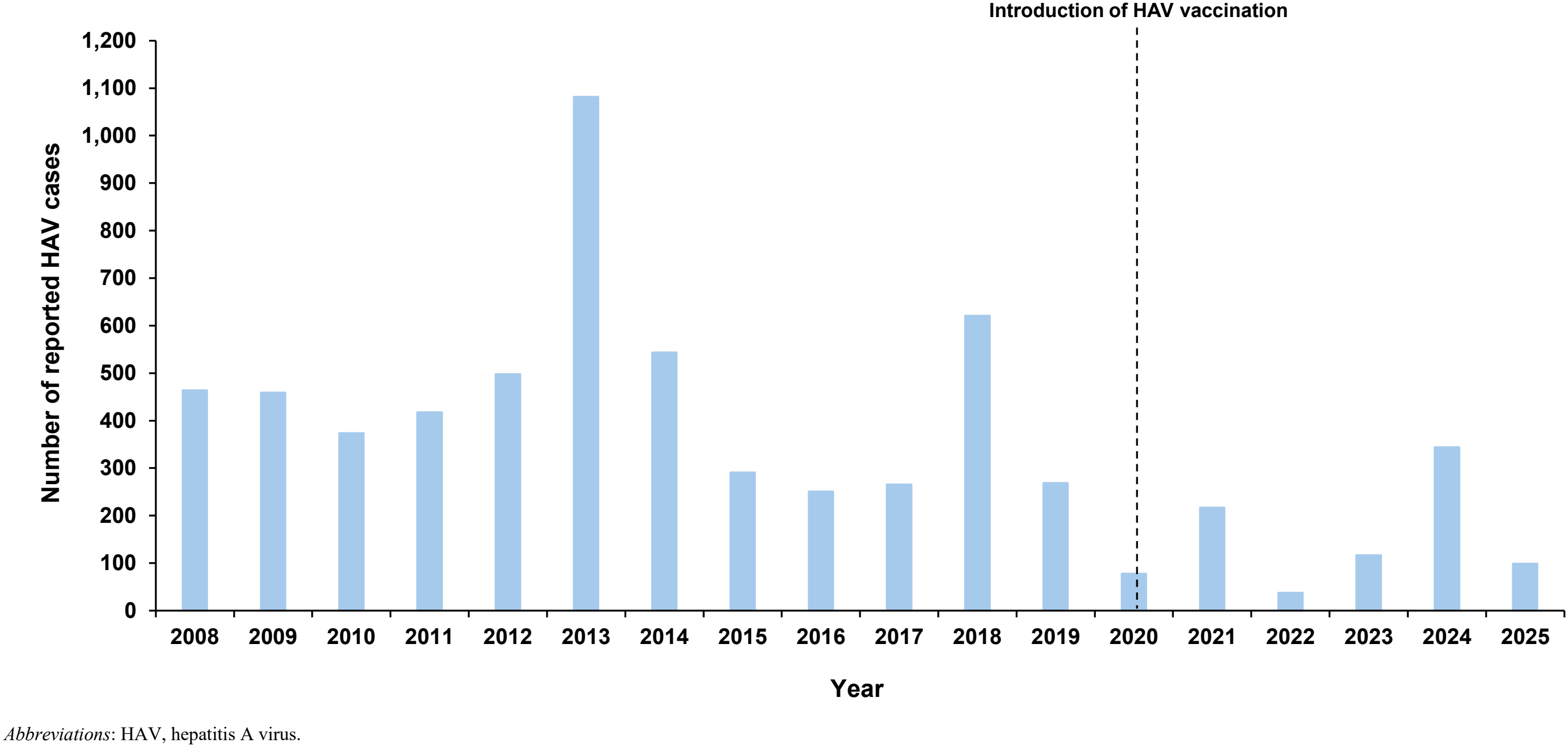
Annual number of notified HAV cases in Jordan, 2008–2025. Data were obtained from the Jordan Ministry of Health [1].

**Table S1.** Strengthening the Reporting of Observational Studies in Epidemiology (STROBE) checklist for cross-sectional studies.

|  | **Item No** | **Recommendation** | **Section** |
|---|---|---|---|
| **Title and abstract** | 1 | (*a*) Indicate the study’s design with a commonly used term in the title or the abstract | Abstract |
|  |  | (*b*) Provide in the abstract an informative and balanced summary of what was done and what was found | Abstract |
| **Introduction** |  |  |  |
| Background/rationale | 2 | Explain the scientific background and rationale for the investigation being reported | Introduction |
| Objectives | 3 | State specific objectives, including any prespecified hypotheses | Introduction |
| **Methods** |  |  |  |
| Study design | 4 | Present key elements of study design early in the paper | Methods (‘*Study design*’) |
| Setting | 5 | Describe the setting, locations, and relevant dates, including periods of recruitment, exposure, follow-up, and data collection | Methods (‘*Study population and data sources*’ & ‘*Study design*’) |
| Participants | 6 | (*a*) Give the eligibility criteria, and the sources and methods of selection of participants | Methods (‘*Study population and data sources*’ & ‘*Study design*’) |
| Variables | 7 | Clearly define all outcomes, exposures, predictors, potential confounders, and effect modifiers. Give diagnostic criteria, if applicable | Methods (‘*Study design*’, ‘*Laboratory methods*’, ‘*Biochemical characterization of individuals with reactive anti-HAV IgM*’, & ‘*Statistical analysis*’) |
| Data sources/ measurement | 8* | For each variable of interest, give sources of data and details of methods of assessment (measurement). Describe comparability of assessment methods if there is more than one group | Methods (‘*Study population and data sources*’, ‘*Laboratory methods*’, ‘*Biochemical characterization of individuals with reactive anti-HAV IgM*’, & ‘*Clinical context of HAV testing*’) |
| Bias | 9 | Describe any efforts to address potential sources of bias | Methods (‘*Study population and data sources*’, ‘*Study design*’, & ‘*Statistical analysis*’) |
| Study size | 10 | Explain how the study size was arrived at | Methods (‘*Study population and data sources*’ & ‘*Study design*’) & Figure S1 in Supplementary Material |
| Quantitative variables | 11 | Explain how quantitative variables were handled in the analyses. If applicable, describe which groupings were chosen and why | Methods (‘*Study design*’, ‘*Statistical analysis*’, & ‘*Biochemical characterization of individuals with reactive anti-HAV IgM*’) |
| Statistical methods | 12 | (*a*) Describe all statistical methods, including those used to control for confounding | Methods (‘*Statistical analysis*’ & ‘*Biochemical characterization of individuals with reactive anti-HAV IgM*’) |
|  |  | (*b*) Describe any methods used to examine subgroups and interactions | Methods (‘*Study design*’ & ‘*Statistical analysis*’) |
|  |  | (*c*) Explain how missing data were addressed | Methods (‘*Study design*’) |
|  |  | (*d*) If applicable, describe analytical methods taking account of sampling strategy | Methods (‘*Study design*’) |
|  |  | (*e*) Describe any sensitivity analyses | Not applicable |
| **Results** |  |  |  |
| Participants | 13* | (a) Report numbers of individuals at each stage of study—eg numbers potentially eligible, examined for eligibility, confirmed eligible, included in the study, completing follow-up, and analysed | Results (‘*Study population*’) & Figure S1 in Supplementary Material |
|  |  | (b) Give reasons for non-participation at each stage | Not applicable (see Methods, ‘*Study design*’) |
|  |  | (c) Consider use of a flow diagram | Figure S1 in Supplementary Material |
| Descriptive data | 14* | (a) Give characteristics of study participants (eg demographic, clinical, social) and information on exposures and potential confounders | Results (‘*Study population*’), Table 1, & Tables S2-S3 in Supplementary Material |
|  |  | (b) Indicate number of participants with missing data for each variable of interest | Not applicable (see Methods, ‘*Study design*’) |
| Outcome data | 15* | Report numbers of outcome events or summary measures | Results (‘*Descriptive patterns in total anti-HAV seroprevalence*’, ‘*Descriptive patterns in anti-HAV IgM seropositivity*’, & ‘*Biochemical evidence of acute hepatitis among individuals with reactive anti-HAV IgM*’), Table 1, & Table S4 in Supplementary Material |
| Main results | 16 | (*a*) Give unadjusted estimates and, if applicable, confounder-adjusted estimates and their precision (eg, 95% confidence interval). Make clear which confounders were adjusted for and why they were included | Results (‘*Factors associated with total anti-HAV seroprevalence*’ & ‘*Factors associated with anti-HAV IgM seropositivity*’), Figures 1-3, & Tables 2-3 |
|  |  | (*b*) Report category boundaries when continuous variables were categorized | Tables 1-3 & Figures 1-5 |
|  |  | (*c*) If relevant, consider translating estimates of relative risk into absolute risk for a meaningful time period | Not applicable |
| Other analyses | 17 | Report other analyses done—eg analyses of subgroups and interactions, and sensitivity analyses | Results (‘*Serological patterns associated with childhood HAV vaccination eligibility*’ & ‘*Biochemical evidence of acute hepatitis among individuals with reactive anti-HAV IgM*’), Figures 4-5, & Figures S2-S3 and Tables S3-S4 in Supplementary Material |
| **Discussion** |  |  |  |
| Key results | 18 | Summarise key results with reference to study objectives | Discussion, paragraphs 1, 3-4, & 16 |
| Limitations | 19 | Discuss limitations of the study, taking into account sources of potential bias or imprecision. Discuss both direction and magnitude of any potential bias | Discussion, paragraphs 11-13 |
| Interpretation | 20 | Give a cautious overall interpretation of results considering objectives, limitations, multiplicity of analyses, results from similar studies, and other relevant evidence | Discussion, paragraphs 2-10 |
| Generalisability | 21 | Discuss the generalisability (external validity) of the study results | Discussion, paragraphs 11 & 13 |
| **Other information** |  |  |  |
| Funding | 22 | Give the source of funding and the role of the funders for the present study and, if applicable, for the original study on which the present article is based | Funding |

<sup>\*</sup>Give information separately for exposed and unexposed groups.

**Table S2.** Proportion of individuals tested for both total anti-HAV and anti-HAV IgM and time between tests, by age group.

| **Age group** | **Individuals tested for total anti-HAV (N=4,409)<sup>†</sup>** | **Individuals tested for both markers (n=2,628)** | **% (95% CI)<sup>\*</sup>** | **Median time between tests, days (IQR)** |
|---|---|---|---|---|
| Children 0-19 years | 622 | 272 | 43.7 (39.9-47.7) | 0 (0-0) |
| Adults ≥20 years | 3,787 | 2,356 | 62.2 (60.7-63.7) | 0 (0-0) |
|  | **Individuals tested for anti-HAV IgM (N=9,090)<sup>†</sup>** | **Individuals tested for both markers (n=2,628)** | **% (95% CI)<sup>\*</sup>** | **Median time between tests, days (IQR)** |
| Children 0-19 years | 1,730 | 276 | 16.0 (14.3-17.8) | 0 (0-0) |
| Adults ≥20 years | 7,360 | 2,352 | 32.0 (30.9-33.0) | 0 (0-0) |

*Abbreviations*: Anti-HAV, antibodies to hepatitis A virus; CI, confidence interval; IgM, immunoglobulin M; IQR, interquartile range.
<sup>\*</sup>95% CIs were calculated using the Wilson score method.
<sup>†</sup>For each marker, one record per individual was retained, corresponding to the earliest available test. Age group was determined based on age at the retained test. An individual’s first total anti-HAV or anti-HAV IgM tests could have occurred on different dates.

**Table S3.** Characteristics of individuals with anti-HAV IgM seropositivity, according to the availability of ALT or TB measurements.

| **Characteristics** | **Total individuals with anti-HAV IgM seropositivity<sup>\*</sup> (N=1,186)** |  |  |
|  | **Individuals with available ALT or TB measurements<sup>†</sup> (n=222)** | **Individuals without available ALT or TB measurements<sup>†</sup> (n=964)** | **Chi-square p-value** |
|  | **n (%)** |  |  |
|---|---|---|---|
| **Age (years)** |  |  | <0.001 |
| 0-9 | 28 (12.6) | 235 (24.4) |  |
| 10-19 | 47 (21.2) | 369 (38.3) |  |
| 20-29 | 76 (34.2) | 209 (21.7) |  |
| 30-39 | 50 (22.5) | 135 (14.0) |  |
| 40-49 | 16 (7.2) | 10 (1.0) |  |
| 50-59 | 4 (1.8) | 3 (0.3) |  |
| 60-69 | 1 (0.5) | 2 (0.2) |  |
| 70+ | 0 (0.0) | 1 (0.1) |  |
| **Sex** |  |  | 0.411 |
| Male | 119 (53.6) | 546 (56.6) |  |
| Female | 103 (46.4) | 418 (43.4) |  |
| **Testing location** |  |  | <0.001 |
| Amman | 199 (89.6) | 478 (49.6) |  |
| Irbid | 15 (6.8) | 112 (11.6) |  |
| Zarqa | 3 (1.4) | 181 (18.8) |  |
| Other governorates<sup>‡</sup> | 5 (2.3) | 193 (20.0) |  |
| **Calendar year of testing** |  |  | <0.001 |
| 2010 | 2 (0.9) | 3 (0.3) |  |
| 2011 | 7 (3.2) | 6 (0.6) |  |
| 2012 | 5 (2.3) | 30 (3.1) |  |
| 2013 | 14 (6.3) | 99 (10.3) |  |
| 2014 | 21 (9.5) | 78 (8.1) |  |
| 2015 | 20 (9.0) | 71 (7.4) |  |
| 2016 | 10 (4.5) | 68 (7.1) |  |
| 2017 | 13 (5.9) | 63 (6.5) |  |
| 2018 | 27 (12.2) | 189 (19.6) |  |
| 2019 | 14 (6.3) | 89 (9.2) |  |
| 2020 | 15 (6.8) | 82 (8.5) |  |
| 2021 | 31 (14.0) | 131 (13.6) |  |
| 2022 | 5 (2.3) | 4 (0.4) |  |
| 2023 | 13 (5.9) | 13 (1.3) |  |
| 2024 | 20 (9.0) | 29 (3.0) |  |
| 2025 | 3 (1.4) | 5 (0.5) |  |
| Jan-May 2026<sup>§</sup> | 2 (0.9) | 4 (0.4) |  |
| **Insurance status** |  |  | <0.001 |
| Not insured | 168 (75.7) | 955 (99.1) |  |
| Insured | 54 (24.3) | 9 (0.9) |  |
| **Encounter type** |  |  | <0.001 |
| Outpatient/walk-in | 87 (39.2) | 137 (14.2) |  |
| Physician referral | 132 (59.5) | 746 (77.4) |  |
| Laboratory referral | 3 (1.4) | 81 (8.4) |  |

*Abbreviations*: ALT, alanine aminotransferase; anti-HAV, antibodies to hepatitis A virus; IgM, immunoglobulin M; TB, total bilirubin.
<sup>\*</sup>The first-ever reactive anti-HAV IgM test result was selected for each individual during the study period, referred to as the index test. The denominator differs from Figure S1 and Table 1 because this analysis used the first-ever reactive anti-HAV IgM result for each individual, whereas Figure S1 and Table 1 were based on one randomly selected IgM record per individual.
<sup>†</sup>Measurements were considered available if the individual had at least one measurement within the prespecified window spanning 14 days before to 30 days after the index test.
<sup>‡</sup>These include Aqaba, Balqa, Jerash, Karak, Ma’an, Madaba, and Tafilah.
<sup>§</sup>The final year was truncated at the end of the study period.

**Table S4.** Availability and biochemical characteristics of ALT and TB measurements among individuals with anti-HAV IgM seropositivity.

| **Total individuals with anti-HAV IgM seropositivity (N=1,186)<sup>\*</sup>** | **n/N** | **% (95% CI)<sup>†</sup>** |
|---|---|---|
| **ALT** |  |  |
| Measurements available<sup>‡</sup> | 210/1,186 | 17.7 (15.6-20.0) |
| Individuals with maximum ALT<sup>§</sup> >200 U/L | 180/210 | 85.7 (80.3-89.8) |
| Maximum ALT<sup>§</sup>, U/L, median (IQR) | 913.0 (489.0-1,984.0) |  |
| **TB measurements** |  |  |
| Measurements available<sup>‡</sup> | 191/1,186 | 16.1 (14.1-18.3) |
| Individuals with maximum TB<sup>§</sup> ≥3.0 mg/dL | 127/191 | 66.5 (59.5-72.8) |
| Maximum TB<sup>§</sup>, mg/dL, median (IQR) | 4.7 (2.0-7.7) |  |
| At least one ALT or TB measurement available<sup>‡</sup> | 222/1,186 | 18.7 (16.6-21.0) |
| Individuals with maximum ALT<sup>§</sup> >200 U/L or maximum TB<sup>§</sup> ≥3.0 mg/dL | 190/222 | 85.6 (80.4-89.6) |

*Abbreviations*: ALT, alanine aminotransferase; anti-HAV, antibodies to hepatitis A virus; CI, confidence interval; IgM, immunoglobulin M; IQR, interquartile range; TB, total bilirubin.
<sup>\*</sup>The first-ever reactive anti-HAV IgM test result was selected for each individual during the study period, referred to as the index test. The denominator differs from Figure S1 and Table 1 because this analysis used the first-ever reactive anti-HAV IgM result for each individual, whereas Figure S1 and Table 1 were based on one randomly selected IgM record per individual.
<sup>†</sup>95% CIs were calculated using the Wilson score method.
<sup>‡</sup>Measurements were considered available if the individual had at least one measurement within the prespecified window spanning 14 days before to 30 days after the index test.
<sup>§</sup>For each individual, the maximum ALT and TB values were defined as the highest measurements recorded within the prespecified window spanning 14 days before to 30 days after the index test. Thresholds for ALT (>200 U/L) and TB (≥3.0 mg/dL) were based on the Centers for Disease Control and Prevention hepatitis A surveillance criteria.

## References

[1] Zeng DY, Li JM, Lin S, et al. Global burden of acute viral hepatitis and its association with socioeconomic development status, 1990-2019. J Hepatol. 2021;75(3):547–556.

[2] World Health Organization. Hepatitis A vaccines: WHO position paper, October 2022. Weekly Epidemiological Record. Available from: https://www.who.int/publications/i/item/who-wer9740-493-512. Accessed on: October 22, 2026.

[3] Cao G, Jing W, Liu J, et al. The global trends and regional differences in incidence and mortality of hepatitis A from 1990 to 2019 and implications for its prevention. Hepatol Int. 2021;15(5):1068–1082.

[4] Wenzel JJ, Allerberger F. Hepatitis A as a foodborne infection. Lancet Infect Dis. 2014;14(10):907–8.

[5] Jacobsen KH. Globalization and the Changing Epidemiology of Hepatitis A Virus. Cold Spring Harb Perspect Med. 2018;8(10):a031716.

[6] Lemon SM, Ott JJ, Van Damme P, et al. Type A viral hepatitis: A summary and update on the molecular virology, epidemiology, pathogenesis and prevention. J Hepatol. 2018;68(1):167–184.

[7] Van Damme P, Pinto RM, Feng Z, et al. Hepatitis A virus infection. Nat Rev Dis Primers. 2023;9(1):51.

[8] Jacobsen KH, Wiersma ST. Hepatitis A virus seroprevalence by age and world region, 1990 and 2005. Vaccine. 2010;28(41):6653–7.

[9] World Health Organization. Immunization, Vaccines and Biologicals: Vaccines for Hepatitis A, B, and E. Available from: https://www.who.int/teams/immunization-vaccines-and-biologicals/diseases/hepatitis. Accessed on: October 22, 2026.

[10] Badur S, Ozturk S, AbdelGhany M, et al. Hepatitis A in the Eastern Mediterranean Region: a comprehensive review. Hum Vaccin Immunother. 2022;18(5):2073146.

[11] Melhem NM, Talhouk R, Rachidi H, et al. Hepatitis A virus in the Middle East and North Africa region: a new challenge. J Viral Hepat. 2014;21(9):605–15.

[12] Itani T, Jacobsen KH, Nguyen T, et al. A new method for imputing country-level estimates of hepatitis A virus endemicity levels in the Eastern Mediterranean region. Vaccine. 2014;32(46):6067–74.

[13] Koroglu M, Jacobsen KH, Demiray T, et al. Socioeconomic indicators are strong predictors of hepatitis A seroprevalence rates in the Middle East and North Africa. J Infect Public Health. 2017;10(5):513–517.

[14] Younes N, Chemaitelly H, Nizamuddin PB, et al. Prevalence of hepatitis A virus among migrant workers in Qatar: A national study. PLoS One. 2024;19(7):e0306753.

[15] Toukan AU, Sharaiha ZK, Abu-el-Rob OA, et al. The seroepidemiology of hepatitis A virus infection in Jordan. Trop Gastroenterol. 1988;9(2):76–9.

[16] Battikhi MN, Battikhi EG. The seroepidemiology of Hepatitis A virus in Amman, Jordan. New Microbiol. 2004;27(3):215–20.

[17] Hayajneh WA, Balbeesi A, Faouri S. Hepatitis A virus age-specific sero-prevalence and risk factors among Jordanian children. J Med Virol. 2015;87(4):569–74.

[18] Kareem N, Al-Salahat K, Bakri FG, et al. Tracking the Epidemiologic Shifts in Hepatitis A Sero-Prevalence Using Age Stratification: A Cross-Sectional Study at Jordan University Hospital. Pathogens. 2021;10(9):1081.

[19] Al-Abdallat H, Omari M, Ismail L, et al. Epidemiological Trends of Hepatitis Viral Infections: A Retrospective Study Utilizing Serological Data from a Tertiary Laboratory in Jordan. High Yield Medical Reviews. 2024;2(2).

[20] Hayajneh WA, Daniels VJ, James CK, et al. Public health impact and cost effectiveness of routine childhood vaccination for hepatitis a in Jordan: a dynamic model approach. BMC Infect Dis. 2018;18(1):119.

[21] Hayajneh WA, Daniels VJ, James CK, et al. Correction to: Public health impact and cost effectiveness of routine childhood vaccination for hepatitis a in Jordan: a dynamic model approach. BMC Infect Dis. 2019;19(1):904.

[22] Jordan News Agency. Ministry of Health introduces hepatitis A vaccine into the national vaccination program [in Arabic]. Available from: https://petra.gov.jo/ar/news/-الصحة-وزارة 2026. 22, October on: Accessed. تدخل-مطعوم-الكبد-الوبائي-أ-ضمن-برنامج-التطعيم-الوطني

[23] Yasin JA, Qtaishat FA, Tamimi M-AA, et al. Knowledge, attitudes, and practices towards hepatitis A virus immunization in Jordan: A nationwide cross-sectional study. Vaccine: X. 2025;25:100696.

[24] Altamimi E, Al-Shorman A, Alkhamaiseh L, et al. Hospitalized Hepatitis A Cases in Jordan: A 10-Year Retrospective Comparison Between Pediatric and Adult Populations. Turk Arch Pediatr. 2026;61(9):807–814.

[25] Abu-Dayyeh I, Naber Z, Meredith LW, et al. A model for public-private partnership during the COVID-19 pandemic: Lessons from Biolab and public laboratories working in the Hashemite Kingdom of Jordan. Influenza Other Respir Viruses. 2023;17(10):e13209.

[26] Abu-Dayyeh I, Chemaitelly H, Al Tibi A, et al. Syphilis epidemiology in Jordan: prevalence, incidence, and seroreversion from 15 years of laboratory-based data. Sci Rep. 2026;16(1):27208.

[27] Abu-Dayyeh I, Chemaitelly H, Al Tibi A, et al. Hepatitis B Virus in Jordan: Prevalence, Incidence and Clearance From Cross-Sectional and Cohort Studies. J Viral Hepat. 2025;32(10):e70075.

[28] Abu-Kwaik J, Rawashdeh A, Saddedin B, et al. Trends in Aeroallergen IgE Sensitization in Jordan: A Decade-Long Observational Study. Immun Inflamm Dis. 2026;14(10):e70533.

[29] Abu-Dayyeh I, Al Tibi A, Ghunaim M, et al. Epidemiology of Neisseria gonorrhoeae in Jordan: prevalence, incidence, and clearance from a national laboratory dataset, 2014-2025. BMC Public Health. 2026;26(1):2655.

[30] Centers for Disease Control and Prevention. Hepatitis A Surveillance Guidance. Available from: https://www.cdc.gov/hepatitis/php/surveillance-guidance/hepatitis-a.html. Accessed on: October 22, 2026.

[31] Centers for Disease Control and Prevention. Clinical Screening and Diagnosis for Hepatitis A. Available from: https://www.cdc.gov/hepatitis-a/hcp/diagnosis-testing/index.html. Accessed on: October 22, 2026.

[32] Jordan Ministry of Health. Communicable Diseases Directorate. Annual Statistical Report of Communicable Diseases, 2025 [in Arabic]. Amman, Jordan: Ministry of Health; 2026. Section: Cases of Hepatitis A by month, Jordan, 2008–2025. Available from: https://www.moh.gov.jo/ebv4.0/root_storage/ar/eb_list_page/للامراض_السنوي_الاحصائي_التقرير 2025_السارية_.pdf. Accessed on: October 22, 2026.

[33] Roche Diagnostics GmbH. Elecsys Anti-HAV: Method sheet. Version 14.0. Available from: https://acrobat.adobe.com/id/urn:aaid:sc:VA6C2:57cea3f9-26f1-4061-9c0a-795f60823b6f. Accessed on: October 22, 2026.

[34] Roche Diagnostics GmbH. Elecsys Anti-HAV II: Method sheet. Version 6.0. Available from: https://acrobat.adobe.com/id/urn:aaid:sc:VA6C2:00ecdcd3-4461-4e0c-976e-b955f5a60548. Accessed on: October 22, 2026.

[35] Roche Diagnostics GmbH. Elecsys Anti-HAV IgM: Method sheet. Version 2.0. Available from: https://acrobat.adobe.com/id/urn:aaid:sc:VA6C2:b2e44fe6-df0a-497d-a505-a00e8599363d. Accessed on: October 22, 2026.

[36] Gholizadeh O, Akbarzadeh S, Ghazanfari Hashemi M, et al. Hepatitis A: Viral Structure, Classification, Life Cycle, Clinical Symptoms, Diagnosis Error, and Vaccination. Can J Infect Dis Med Microbiol. 2023;2023:4263309.

[37] Bohm K, Filomena A, Schneiderhan-Marra N, et al. Validation of HAV biomarker 2A for differential diagnostic of hepatitis A infected and vaccinated individuals using multiplex serology. Vaccine. 2017;35(43):5883–5889.

[38] Newcombe RG. Two-sided confidence intervals for the single proportion: comparison of seven methods. Stat Med. 1998;17(8):857–72.

[39] Barros AJ, Hirakata VN. Alternatives for logistic regression in cross-sectional studies: an empirical comparison of models that directly estimate the prevalence ratio. BMC Med Res Methodol. 2003;3:21.

[40] Zou G. A modified poisson regression approach to prospective studies with binary data. Am J Epidemiol. 2004;159(7):702–6.

[41] Basta NE, Halloran ME. Evaluating the Effectiveness of Vaccines Using a Regression Discontinuity Design. Am J Epidemiol. 2019;188(6):987–990.

[42] Roche Diagnostics GmbH. ALTP Alanine Aminotransferase acc. to IFCC with pyridoxal phosphate activation. Version 1.0. Available from: https://elabdoc-prod.roche.com/eLD/api/downloads/4075f9ea-91ed-e811-df87-00215a9b3428?countryIsoCode=be. Accessed on: November 4, 2026.

[43] Roche Diagnostics GmbH. ASTP Aspartate Aminotransferase acc. to IFCC with pyridoxal phosphate activation. Version 1.0. Available from: https://acrobat.adobe.com/id/urn:aaid:sc:VA6C2:717c4374-7e3c-4c99-9720-450132843ae6. Accessed on: November 4, 2026.

[44] Roche Diagnostics GmbH. BILT3 Bilirubin Total Gen.3. Version 3.0. Available from: https://acrobat.adobe.com/id/urn:aaid:sc:VA6C2:731605ae-e675-4695-8343-60a801f78977. Accessed on: November 4, 2026.

[45] Kwo PY, Cohen SM, Lim JK. ACG Clinical Guideline: Evaluation of Abnormal Liver Chemistries. Am J Gastroenterol. 2017;112(1):18–35.

[46] Dagan R, Leventhal A, Anis E, et al. Incidence of hepatitis A in Israel following universal immunization of toddlers. JAMA. 2005;294(2):202–10.

[47] Wasley A, Samandari T, Bell BP. Incidence of hepatitis A in the United States in the era of vaccination. JAMA. 2005;294(2):194–201.

[48] Vacchino MN. Incidence of Hepatitis A in Argentina after vaccination. J Viral Hepat. 2008;15 Suppl 2:47–50.

[49] Kao HW, Ashcavai M, Redeker AG. The persistence of hepatitis A IgM antibody after acute clinical hepatitis A. Hepatology. 1984;4(5):933–6.

[50] Nainan OV, Xia G, Vaughan G, et al. Diagnosis of hepatitis a virus infection: a molecular approach. Clin Microbiol Rev. 2006;19(1):63–79.

[51] Castrodale L, Fiore A, Schmidt T. Detection of immunoglobulin M antibody to hepatitis A virus in Alaska residents without other evidence of hepatitis. Clin Infect Dis. 2005;41(9):e86–8.

[52] Abu-Dayyeh I, Chemaitelly H, Ghunaim M, et al. Patterns and trends of hepatitis C virus infection in Jordan: an observational study. Front Public Health. 2023;11:1280427.

## References

[1] Jordan Ministry of Health. Communicable Diseases Directorate. Annual Statistical Report of Communicable Diseases, 2025 [in Arabic]. Amman, Jordan: Ministry of Health; 2026. Section: Cases of Hepatitis A by month, Jordan, 2008–2025. Available from: https://www.moh.gov.jo/ebv4.0/root_storage/ar/eb_list_page/للامراض_السنوي_الاحصائي_التقرير 2025_السارية_.pdf. Accessed on: October 22, 2026.

